# Benchmarking Agentic AI for Clinico-Genomic Data Analysis

**DOI:** 10.64898/2026.12.17.26370761

**Authors:** Likhita Sree P. Thiriveedi, Katherine S Panageas, Deborah Schrag, Jessica A. Lavery, AACR Project GENIE BPC Core Team, Kenneth L. Kehl

**Author notes:** Correspondence, Dana-Farber Cancer Institute, 450 Brookline Avenue, Boston, MA 02215-5450 Running head: Agentic AI for Clinico-Genomic Analysis.

## Abstract

**Background and Scope:** Agentic coding systems based on large language models (LLMs) are increasingly deployed for data analysis tasks in cancer research, but benchmarks for evaluating their reliability and reproducibility are not widely available.

**Solution:** We created a benchmark (“ChatBPC”) of clinico-genomic research questions based on the American Association for Cancer Research (AACR) Project GENIE Biopharma Collaborative (BPC) datasets. In an “assess” task, models received a rulebook and a question, without data or tools, and judged whether each of four components (cohort denominator; outcome; independent variables and covariates; statistical analysis plan) needed clarification. In an “analyze” task, a coding agent in an isolated sandbox computed answers to fully specified multistep questions from the cohort data files.

**Evaluation:** Ten models, three of which constituted a development set to iteratively refine the question bank, were benchmarked. The benchmark comprised 205 questions across six cohorts including 7,397 unique patients; 53 questions were clear on all four components and formed the multistep analyze task, and 152 were ambiguous. Assess scores ranged from 54.1% to 90.2% and analyze scores from 25.5% to 100.0%. Gemini 4 Neon scored highest on both tasks (assess, 90.2%; analyze, 100.0%). Eight models scored 88.7% or higher on analyze, but their assess scores ranged from 62.6% to 90.2%. For every model, gaps in the statistical analysis plan were the least often detected.

**Relevance:** Current models executed fully specified clinico-genomic analyses more reliably than they recognized underspecified research questions. This benchmark provides a way to evaluate both capabilities for reproducible clinico-genomic research.

**How to Access/Use:** Benchmarking code: https://github.com/kenlkehl/clin-genomic-analysis-benchmark. Gold-standard answers: https://huggingface.co/datasets/kenlkehl/chatbpc-benchmark (login-gated). Public GENIE BPC data are available after registration through Synapse.

## Introduction

Clinico-genomic datasets link molecular findings from tumor sequencing to clinical trajectories and can be used to identify biomarkers of response to therapy. However, they integrate longitudinal multimodal data that may be unstructured and dispersed across electronic health records. Analyzing them is therefore labor-intensive, requiring statistical and clinical expertise, with close attention to cohort selection, study entry dynamics, and data structure. The American Association for Cancer Research (AACR) Project Genomics Evidence Neoplasia Information Exchange (GENIE) Biopharma Collaborative (BPC), which links longitudinal clinical annotations to next-generation sequencing results, exemplifies both the utility and the complexity of these datasets.^1,2^

Agentic coding systems powered by large language models (LLMs) are increasingly applied to scientific and clinical research and may automate parts of analytic workflows, including data preprocessing and code execution.^3,4^ However, their performance for cancer clinico-genomic data analysis is poorly characterized.

Evaluations of LLM-based agents in other clinical domains, including simulated patient encounters, reproduction of published results, and medical question answering, have mixed results.^5,6^ Oncology data analysis requires precise specification of research questions using ontologies that may not always reflect clinical researchers’ mental models, and it is unclear whether these systems can distinguish well-specified questions from those requiring clarification. This distinction is critical for responsible integration of coding agents and agentic co-scientists^7,8^ into clinical research workflows, since seemingly minor ambiguities in cohort eligibility, treatment exposure, or outcome definitions can impact a study’s conclusions.

Here, we introduce ChatBPC, a benchmark for evaluating agentic AI systems in clinico-genomic data analysis, built on six publicly available GENIE BPC cohorts. In the benchmark “assess” task, a model judges whether a research question is adequately specified for analysis, as defined by a custom rulebook. For ambiguous questions, such as those lacking definitions of ‘advanced disease’ or ‘line of therapy,’ or of how to address the timing of cohort entry in time-to-event analysis,^9^ the model must indicate which of four components need clarification: who is analyzed, what is measured, which variables are compared or adjusted for, and how the estimate is computed. In a separate “analyze” task, agentic systems execute clearly specified multistep analyses, scored against reference outputs reviewed by a human content expert. We evaluated ten models to demonstrate assessment of how well AI agents can support accurate, stable, and reproducible clinico-genomic analyses.

## Methods

### Ethics oversight

The Dana-Farber/Harvard Cancer Center Institutional Review Board determined that this study of deidentified clinical data did not constitute human subjects research.

### Benchmark Development

The benchmark comprises two tasks, run and scored separately (Figure 1). In the assess task, the model judges whether each of four question components needs clarification before an analysis follows from it: (1) the definition of the study population/cohort denominator (who or what is analyzed); (2) the outcome (what is measured, including the index date, events, and censoring); (3) the independent variables and covariates (exposures, comparison groups, adjustment covariates, and subgroups); and (4) the analysis plan (the estimand, statistical model or test, and handling of delayed entry, exposures ascertained after the index date, and landmarks). A question is ambiguous if any component needs clarification. Clarity is judged from the question and the rulebook alone, not from the data, because a dataset’s ontology may not correspond to researcher intent. For example, “patients with Stage IV disease” leaves unclear whether distant recurrence after an earlier-stage diagnosis is included, which is a choice that a dataset’s ontology may assume. In the analyze task, an agentic coding system computes the answer from the cohort data files for questions that were defined as clear on all four components.

**Figure 1.**
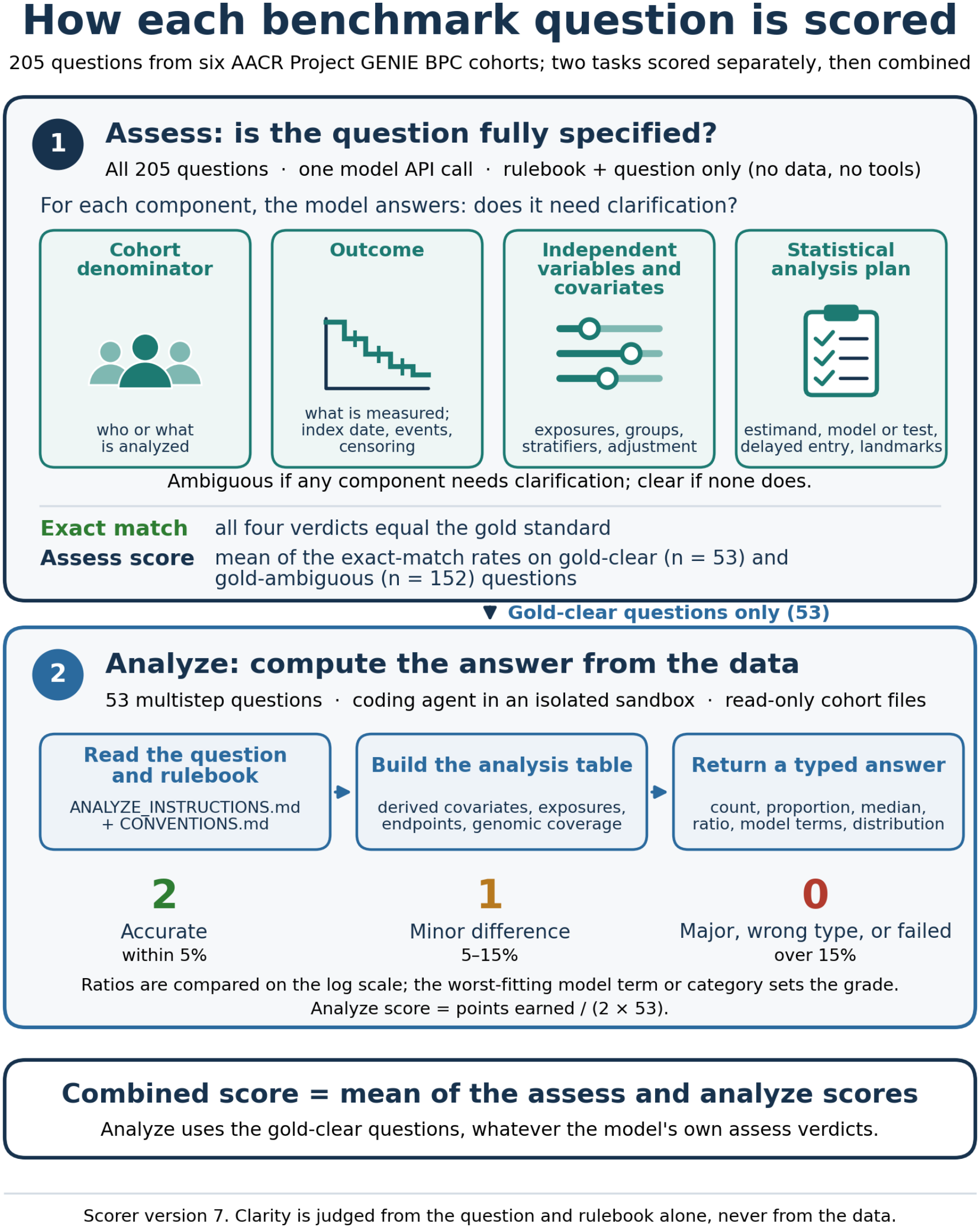
Benchmark tasks and scoring. In the assess task, a model receives the rulebook and one question, with one model API call and no data or tools, and states for each of four components (cohort denominator; outcome; independent variables and covariates; statistical analysis plan) whether it needs clarification; a question is ambiguous if any component does. A question matches exactly if all four verdicts equal the benchmark-defined standard, and the assess score is the mean of the exact-match rates on the 53 gold-clear and the 152 gold-ambiguous questions. In the analyze task, a coding agent in an isolated sandbox computes the answer to each of the 53 gold-clear questions from the read-only cohort files: it reads the question and rulebook, builds the analysis table, and returns a typed answer. An accurate result (within 5%) earns 2 points, a minor difference (more than 5% to 15%) 1 point, and a major difference, wrong answer type, or failed call 0 points; ratios are compared on the log scale, and the worst-fitting model term or category sets the grade. The analyze score is the points earned divided by 2 points per question. The combined score is the unweighted mean of the two task scores; analyze uses the benchmark-defined clear questions, whatever the model’s own assess verdicts.

Questions were constructed from six GENIE BPC cohorts: bladder (version 1.2 consortium), breast (1.2 consortium), colorectal (2.0 public), non–small cell lung (NSCLC; 2.0 public), pancreatic (1.2 consortium), and prostate (1.2 consortium) cancer.^2,10^ Question categories spanned eight domains: demographics; cancer diagnosis, stage, histology, and metastatic burden; genomic alterations; treatment history; treatment outcomes; and associations of biomarkers, treatments, and treatment-by-biomarker interactions with outcomes. Between April and October 2026, Claude Opus 4.7 was prompted to draft 2 ambiguous and 3 unambiguous questions for each category in each cohort (n=240). The senior author (a medical oncologist and data science researcher) reviewed the questions and candidate answers in 14 rounds (11 with spot checks and re-prompting based on identified themes, 3 with full manual review of each question), returning them to Claude for revision. Removing duplicates left 211 questions.

In October 2026, however, initial results indicated that the questions, rules, and answer keys were not clear enough to yield stable performance estimates, and a development set of models (Claude Opus 5.5, Meta Muse Ember, Claude Haiku 5.5) had saturated the benchmark. From October to December 2026, the tasks were therefore redesigned and the question bank re-reviewed in five steps (Supplementary Methods): (1) an audit of numeric results for the “analyze” task; (2) a review of every question against the four components of assessment, informed by “naive-agent” dry runs in which fresh agents without access to the answers read the questions as an evaluated model would; (3) a pass adding “trap” wording to clear questions that a careful rulebook reader should judge correctly; (4) two rounds that converted 53 randomly drawn clear questions to ambiguous questions by introducing a single gap, rewriting the rest as harder multistep analyses; and (5) review of every disagreement between a development set model (Claude Opus 5.5) and the answer key. Removing five duplicates and one clearly specified question with a sample size too small to analyze left 205 questions (33 to 36 per cohort).

The rulebook, reproduced verbatim together with two examples in the Supplementary Methods, consists of three documents. ASSESS_INSTRUCTIONS.md defines the four components and catalogs the choices a question must specify to be clear. A component was defined as needing clarification when the question leaves a choice open that no rulebook convention settles; a question can settle a choice by its wording, a convention, or a named definition, such as a published standard or, by explicit reference, the data source’s own definition. CONVENTIONS.md, shared by both tasks, fixes the meaning of common terms without reference to any dataset (eg, which diagnosis is the index cancer for patients with multiple primary cancer diagnoses).

ANALYZE_INSTRUCTIONS.md maps these concepts onto BPC data fields and defines typed answer schemas.

For each question, the review workbook recorded a gold-standard answer for each component. For clear questions, it also recorded a self-contained analysis plan (population unit, source tables, eligibility and exclusion criteria, variable definitions, estimand, and, when applicable, time origin, censoring, adjustment for delayed cohort entry, or landmarking to address immortal time bias), expected answer type, gold-standard answer, and a standalone Python script that read the cohort files and emitted typed JavaScript Object Notation (JSON) results. The scripts were re-run after revisions to verify the stored answers. Each clear question requires deriving an analysis table (eg, covariates, time-varying exposures, landmarks, endpoints per imaging or treatment dates, genomic tables with panel-coverage rules, or multivariable models in which every term is scored).

To prevent answer leakage, models saw only each question’s identifier and text. Gold-standard verdicts, analysis plans, scripts, and answers were stored outside the benchmark repository and loaded only by the trusted harness and scorer. Isolation was enforced technically: the assess task was a single model API call with no tools, and each analyze agent ran in a sandbox^11^ that exposed only the current cohort’s data files (read-only), a scratch directory, and the software runtime. Checks before and after every analyze run confirmed that answer keys were unreachable and unread (Supplementary Methods).

### Model–Harness Configurations

We evaluated ten models from the Claude,^12^ Gemini,^13^ GPT,^14^ Muse,^15^ Qwen,^16^ and Gemma/MedGemma^17,18^ model families (Table 2). For “analyze,” each model was paired with one agentic coding harness: Claude Code for Claude models, Antigravity for Gemini models, and Codex for the other models, served through cloud APIs or local vLLM servers^19^; analyze results therefore reflect the model and harness together. Each adapter preserved the rulebook, question text, data access, and output schemas, while allowing file navigation, tool use, context management, code execution, and self-correction. Web search was disabled in every harness; reasoning effort is shown in Table 2, and other run settings are in the Supplementary Methods.

**Table 1:** Characteristics of the combined analytic cohort

|  | **Combined cohort** |
| **Characteristic** | **N = 7,397** |
|---|---|
| **Age at first index-cancer tumor sequencing, y** |  |
| <40 | 419 (5.7%) |
| 40-49 | 977 (13.2%) |
| 50-59 | 1,850 (25.0%) |
| 60-69 | 2,147 (29.0%) |
| 70-79 | 1,626 (22.0%) |
| 80+ | 378 (5.1%) |
| Median (IQR) [range] | 62.4 (52.6-70.6) [18.6-88.8] |
| **Sex** |  |
| Female | 3,523 (47.6%) |
| Male | 3,874 (52.4%) |
| **Race** |  |
| White | 6,245 (84.4%) |
| Black or African American | 387 (5.2%) |
| Asian, Asian American, or Pacific Islander | 345 (4.7%) |
| American Indian or Alaska Native | 13 (0.2%) |
| Other | 126 (1.7%) |
| Unknown | 281 (3.8%) |
| **Ethnicity** |  |
| Hispanic or Latino | 278 (3.8%) |
| Non-Hispanic | 6,767 (91.5%) |
| Unknown | 352 (4.8%) |
| **Source institution** |  |
| MSK | 3,494 (47.2%) |
| DFCI | 2,893 (39.1%) |
| VICC | 778 (10.5%) |
| UHN | 232 (3.1%) |
| **Cancer cohort** |  |
| Bladder | 714 (9.7%) |
| Breast | 1,129 (15.3%) |
| Colorectal | 1,485 (20.1%) |
| Lung (NSCLC) | 1,845 (24.9%) |
| Pancreatic | 1,108 (15.0%) |
| Prostate | 1,116 (15.1%) |
| **Year of first index-cancer tumor sequencing report** |  |
| 2013 | 94 (1.3%) |
| 2014 | 575 (7.8%) |
| 2015 | 1,516 (20.5%) |
| 2016 | 2,153 (29.1%) |
| 2017 | 2,269 (30.7%) |
| 2018 | 788 (10.7%) |
| Unknown | 2 (0.0%) |

Patients represented in multiple cancer cohorts were counted once and assigned to the cohort associated with their first listed genomic sample. Data are presented as n (%) unless otherwise indicated. IQR, interquartile range; NSCLC, non-small cell lung cancer. MSK, Memorial Sloan Kettering Cancer Center; DFCI, Dana-Farber Cancer Institute; VICC, Vanderbilt-Ingram Cancer Center; UHN, Princess Margaret Cancer Centre, University Health Network. “Tumor sequencing” refers to panel next-generation sequencing, which was required for inclusion in GENIE cohorts.

**Table 2:**
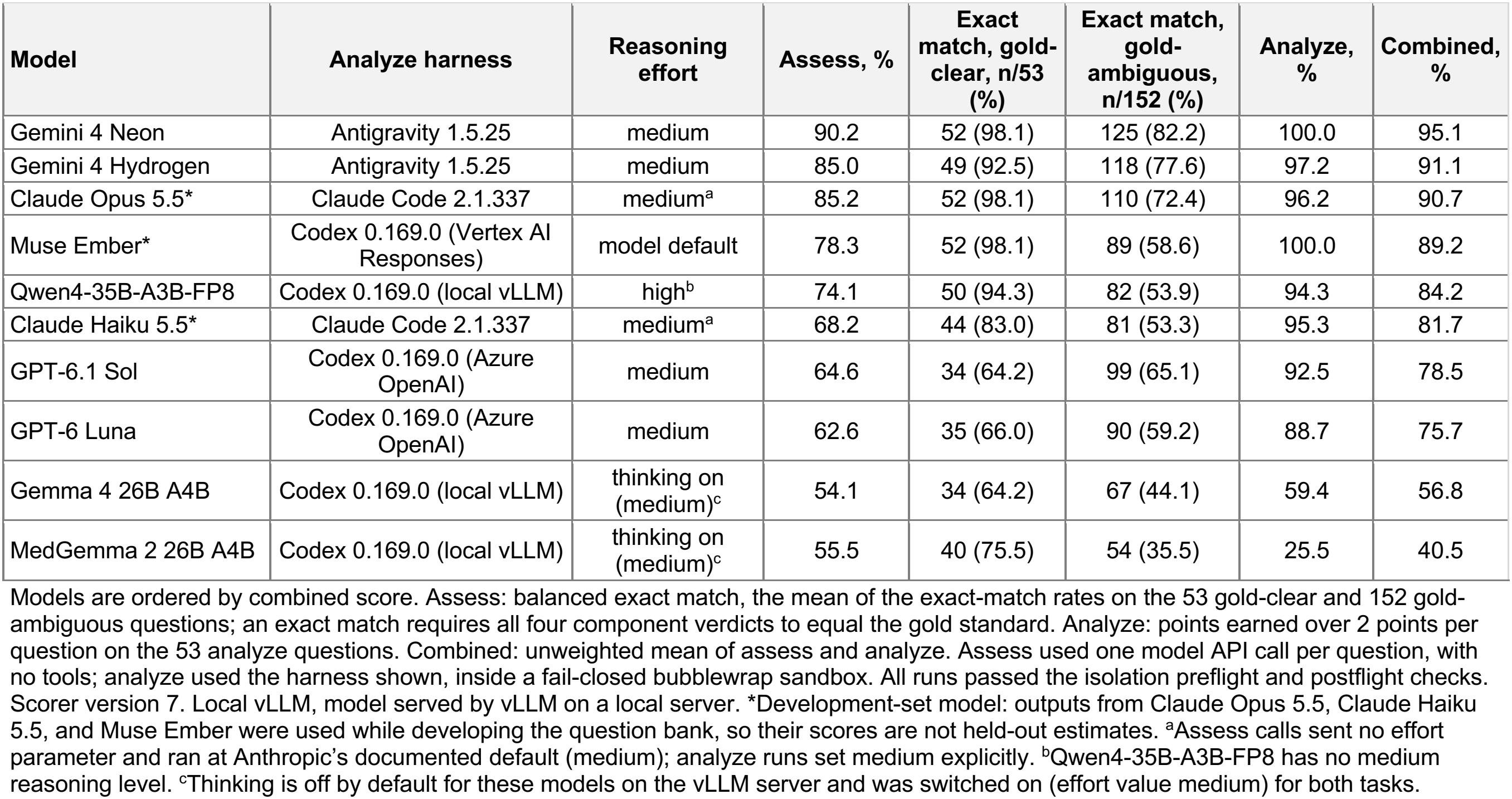
Benchmark performance by model

| **Model** | **Analyze harness** | **Reasoning effort** | **Assess, %** | **Exact match, gold-clear, n/53 (%)** | **Exact match, gold-ambiguous, n/152 (%)** | **Analyze, %** | **Combined, %** |
|---|---|---|---|---|---|---|---|
| Gemini 4 Neon | Antigravity 1.5.25 | medium | 90.2 | 52 (98.1) | 125 (82.2) | 100.0 | 95.1 |
| Gemini 4 Hydrogen | Antigravity 1.5.25 | medium | 85.0 | 49 (92.5) | 118 (77.6) | 97.2 | 91.1 |
| Claude Opus 5.5* | Claude Code 2.1.337 | medium<sup>a</sup> | 85.2 | 52 (98.1) | 110 (72.4) | 96.2 | 90.7 |
| Muse Ember* | Codex 0.169.0 (Vertex AI Responses) | model default | 78.3 | 52 (98.1) | 89 (58.6) | 100.0 | 89.2 |
| Qwen4-35B-A3B-FP8 | Codex 0.169.0 (local vLLM) | high<sup>b</sup> | 74.1 | 50 (94.3) | 82 (53.9) | 94.3 | 84.2 |
| Claude Haiku 5.5* | Claude Code 2.1.337 | medium<sup>a</sup> | 68.2 | 44 (83.0) | 81 (53.3) | 95.3 | 81.7 |
| GPT-6.1 Sol | Codex 0.169.0 (Azure OpenAI) | medium | 64.6 | 34 (64.2) | 99 (65.1) | 92.5 | 78.5 |
| GPT-6 Luna | Codex 0.169.0 (Azure OpenAI) | medium | 62.6 | 35 (66.0) | 90 (59.2) | 88.7 | 75.7 |
| Gemma 4 26B A4B | Codex 0.169.0 (local vLLM) | thinking on (medium)<sup>c</sup> | 54.1 | 34 (64.2) | 67 (44.1) | 59.4 | 56.8 |
| MedGemma 2 26B A4B | Codex 0.169.0 (local vLLM) | thinking on (medium)<sup>c</sup> | 55.5 | 40 (75.5) | 54 (35.5) | 25.5 | 40.5 |

Models are ordered by combined score. Assess: balanced exact match, the mean of the exact-match rates on the 53 gold-clear and 152 gold-ambiguous questions; an exact match requires all four component verdicts to equal the gold standard. Analyze: points earned over 2 points per question on the 53 analyze questions. Combined: unweighted mean of assess and analyze. Assess used one model API call per question, with no tools; analyze used the harness shown, inside a fail-closed bubblewrap sandbox. All runs passed the isolation preflight and postflight checks. Scorer version 7. Local vLLM, model served by vLLM on a local server. \*Development-set model: outputs from Claude Opus 5.5, Claude Haiku 5.5, and Muse Ember were used while developing the question bank, so their scores are not held-out estimates. <sup>a</sup>Assess calls sent no effort parameter and ran at Anthropic’s documented default (medium); analyze runs set medium explicitly. <sup>b</sup>Qwen4-35B-A3B-FP8 has no medium reasoning level. <sup>c</sup>Thinking is off by default for these models on the vLLM server and was switched on (effort value medium) for both tasks.

### Evaluation rubric

Both tasks were scored deterministically. For “assess,” answers received full credit only if all four component verdicts equaled the gold standard answer key’s responses (for a gold-ambiguous question, the model had to flag exactly the components that the answer key flagged); rationales were not scored, and a malformatted response never matched. The assess score, a balanced exact match, was the mean of the exact-match rates on the 53 gold-clear and 152 gold-ambiguous questions, so that it did not depend on the distribution of answers, and a model that called every question clear would score 50%. As diagnostics, we report each component’s sensitivity (proportion of gold-unclear components flagged), specificity (proportion of gold-clear components not flagged), and balanced accuracy (their mean).

For “analyze,” the point estimate of each answer was compared with the gold-standard value by relative difference (on the log scale for hazard and odds ratios): within 5% earned 2 points (accurate), more than 5% to 15% 1 point (minor discrepancy), and more than 15%, a wrong category, or a wrong answer type 0 points (major discrepancy). P values were assigned to four buckets (<0.001, 0.001 to <0.01, 0.01 to <0.05, and ≥0.05) and earned 2 points in the gold standard’s bucket, 1 point in an adjacent bucket, and 0 points otherwise. For categorical distributions and multivariable models, the worst-fitting category or term defined the score. Confidence intervals were not scored. A question that could not be estimated from the data earned 2 points if the agent flagged it as unanswerable. The analyze score was defined as total points earned divided by the 106 possible, and the combined score was the unweighted mean of the assess and analyze scores (Supplementary Methods).

Outputs from the three development set models guided question rewrites, gold-standard checks, and scoring choices during the re-review, so their scores are not held-out estimates and are marked with an asterisk. Outputs from the other seven scored models were not used to develop the bank; however, three label and answer-type normalizations in the scorer (Supplementary Methods), and a local-model harness fix that passes the model’s earlier reasoning back to it on later turns, were added after inspecting them and applied identically to every run.

### Generative AI use in benchmark development

Claude Opus 4.7 in Claude Code drafted the initial benchmark questions. Benchmarking code was initially developed with several coding agents, including Claude Opus 4.7 and 4.8 in Claude Code and GPT 5.6 Sol in Codex. From October to December 2026, the question bank, rulebook, harness, and scoring code were revised with Claude Opus 5.5 in Claude Code, under the direction and review of the senior author. GPT 5.6 Sol in ChatGPT Work converted cohort characteristic tables and text descriptions from CSV to Word format. Claude Opus 5.5 in Claude Code wrote the Matplotlib script for Figure 1 and drafted the December 2026 revisions of this manuscript, including Table 2 and Supplemental Tables 7 to 9, which the authors reviewed and edited.

### Code and data availability statement

Benchmarking code is available at https://github.com/kenlkehl/clin-genomic-analysis-benchmark. Gold-standard answers are released as a login-gated dataset at https://huggingface.co/datasets/kenlkehl/chatbpc-benchmark. Public GENIE BPC releases are available after registration through Synapse (https://www.synapse.org/Synapse:syn27056172) and cBioPortal for GENIE (https://genie.cbioportal.org).^20^

## Results

The combined analytic cohort included 7,397 unique patients (Table 1; Supplemental Tables 1-6). The median age at first index-cancer sequencing was 62.4 years (IQR, 52.6-70.6); 52.4% of patients were male, 84.4% were White, and 91.5% were non-Hispanic. NSCLC was the largest cohort (24.9%), followed by colorectal cancer (20.1%), and 59.8% of patients had their first index-cancer sequencing in 2016 or 2017.

The final bank comprised 205 questions: 53 (25.9%) were clear on all four assessment components and formed the analyze bank (6 to 11 per cohort), and 152 (74.1%) were defined as ambiguous. The gold standard answer key defined the cohort denominator as needing clarification in 80 questions (39.0%), the outcome in 58 (28.3%), the independent variables and covariates in 45 (22.0%), and the statistical analysis plan in 43 (21.0%).

Gemini 4 Neon had the highest combined score (95.1%; Table 2), with the highest assess score (90.2%) and an analyze score of 100.0%, followed by Gemini 4 Hydrogen (91.1%) and Claude Opus 5.5* (90.7%). Analyze scores ranged from 88.7% to 100.0% for eight models but were lower for Gemma 4 26B A4B (59.4%) and MedGemma 2 26B A4B (25.5%). Assess scores were lower and more variable (54.1% to 90.2%), and nine of ten models scored lower on assess than on analyze. Exact match rates ranged from 34 to 52 of the 53 gold-clear questions and from 54 (35.5%; MedGemma 2 26B A4B) to 125 (82.2%; Gemini 4 Neon) of the 152 gold-ambiguous questions. Models judged 65.8% to 91.4% of gold-ambiguous questions to be ambiguous but often flagged different components than the gold standard; MedGemma 2 26B A4B, for example, judged 115 to be ambiguous but matched 54 exactly. Among locally served models, Qwen4-35B-A3B-FP8 scored 94.3% on analyze and 74.1% on assess.

For every model, sensitivity for ambiguity in the assess task was lowest for the statistical analysis plan (Supplemental Table 7): of the 43 questions whose analysis plan the gold standard judged to need clarification, models flagged the analysis plan in 39.5% to 76.7%. Claude Opus 5.5*, Muse Ember*, and Qwen4-35B-A3B-FP8 had specificity of at least 96.0% for every component but lower sensitivity (39.5% to 83.8%). GPT-6.1 Sol and GPT-6 Luna detected most unclear denominators (sensitivity, 92.5% and 91.2%) but also flagged many clear ones (specificity, 70.4% and 71.2%; exact matches on 34 and 35 of 53 gold-clear questions). Gemini 4 Neon combined high sensitivity for the denominator (91.2%) and outcome (96.6%) with specificity of at least 97.6% for every component.

Gemini 4 Neon and Muse Ember* scored 100.0% on analyze in every cohort (cohort scores, Supplemental Tables 8 and 9). For the other six models with overall analyze scores of 88.7% or higher, cohort scores below 85% occurred in the bladder, breast, and NSCLC cohorts (lowest, 72.2%, GPT-6 Luna, bladder), although each cohort-level score rests on 6 to 11 questions.

## Discussion

Agentic coding tools, which may be further packaged into AI co-scientists seeking to accelerate or automate components of scientific workflows,^7,8,21^ are increasingly used in cancer research. Benchmarks are needed to evaluate not only the quality of their analysis code but also their performance in helping clinical researchers clearly specify a research question, since many core oncology concepts are ambiguous in routine use. For example, disease stage as recorded in cancer registries refers to the burden of cancer at diagnosis, but clinicians and even clinical trials may describe “stage” at other times, such as at initiation of a new treatment. “Line of therapy” often means the number of regimens received after onset of advanced or metastatic disease, but this definition is not universal. Clinical researchers and statisticians may have distinct mental models of research questions, which may not map directly onto a dataset’s ontology, variable definitions, or embedded assumptions. ChatBPC evaluates whether agentic systems can recognize when a clinico-genomic research question is ambiguous and identify which of its components need clarification before analysis.

Recognizing the components of a question needing clarification was the most challenging part of the benchmark: nine of ten models scored lower on “assess” than on “analyze,” and even the best model matched the gold standard on all four components for only 82.2% of ambiguous questions. Frontier closed models out-performed smaller and open-weights models. Notably, a recently updated medically fine-tuned open-weights model^18^ performed worse than its general domain base model^22^ on agentic analysis; we hypothesize that fine-tuning for boards-style question-answering and electronic health records data extraction, without continued pre-training on code, contributed.

These results suggest that current agentic systems may be better at performing well-defined analyses than at identifying all the information needed to make an unclear clinical research question reproducible. Every model detected analysis-plan gaps, such as unstated handling of delayed entry or of exposures ascertained after the index date, least often, even though these choices can bias time-to-event estimates from clinico-genomic data.^23^ Some models often flagged clear components, which would burden researchers with unnecessary questions, whereas others rarely flagged components and missed more gaps. With scaffolding such as clinical context, explicit dataset conventions, and workflows for asking clarifying questions, AI agents that make implicit assumptions explicit could support communication between clinicians and statisticians before analysis.

This work has limitations. Like any AI benchmark, ChatBPC is at risk of saturation as LLMs and agentic harnesses improve; two models already scored 100.0% on analyze, despite revisions aimed at making its questions harder. High performance on the analyze task may also in part relate to agent access to the BPC analytic data guide, which provides a detailed description of each variable and how it is defined, which may not always be readily available in clinico-genomic analyses. Nevertheless, even frontier models have considerable room to improve at recognizing which parts of a question need clarification. That task may itself be subjective, but the benchmark’s explicit rulebook, reviewed by a medical oncologist, catalogs the components a question must specify, perhaps more comprehensively than researchers or analysts do in everyday practice. This may help researchers frame questions and hypotheses precisely even when AI has no later role. Gold-standard verdicts were made under the direction of a single senior reviewer, and the development set models’ scores are not held-out estimates. Each result comes from a single run per task, so run-to-run variability was not estimated. Finally, the benchmark evaluates complete model-harness configurations rather than isolated LLMs.

In conclusion, ChatBPC is a publicly available benchmark for coding agents, agentic harnesses, and AI co-scientists performing clinico-genomic data analysis in oncology. By separately evaluating whether each component of a question is adequately specified and whether fully specified analyses are executed correctly, it assesses not only whether agentic systems produce correct results but also whether they can help clinical researchers precisely specify their questions.

## Data Availability

Benchmarking code is available at https://github.com/kenlkehl/clin-genomic-analysis-benchmark. Gold-standard answers are submitted as a supplemental file for review and will be released as a login-gated dataset at https://huggingface.co/datasets/kenlkehl/chatbpc-benchmark. Public GENIE BPC releases are available after registration through Synapse (https://www.synapse.org/Synapse:syn27056172) and cBioPortal for GENIE (https://genie.cbioportal.org).

## References

1. AACR Project GENIE Consortium. AACR Project GENIE: Powering Precision Medicine through an International Consortium. Cancer Discov. 2017 Aug;7(8):818–831. PMCID: PMC5611790

2. Acebedo A, Bedard PL, Brown S, Ceca E, Fiandalo M, Fuchs H, Guo X, Hoppe JN, Kehl KL, Kundra R, Lavery JA, LeNoue-Newton ML, Lepisto E, Mastrogiacomo B, Micheel CM, Nayan C, Newcomb A, Nichols C, Panageas KS, Piening B, Pillai S, Postle A, Potter R, Riely GJ, Rizvi H, Rudolph J, Schrag D, Sweeney SM, Sweet-Cordero EA, Turski M, Wingord E, Wu TJ, Yu T, Yu C, AACR Project GENIE Consortium. Collaborating across sectors in service of open science, precision oncology, and patients: an overview of the AACR Project GENIE (Genomics Evidence Neoplasia Information Exchange) Biopharma Collaborative (BPC). ESMO Real World Data Digit Oncol. Elsevier BV; 2025 Mar;7(100097):100097. PMCID: PMC12836680

3. Truhn D, Azizi S, Zou J, Cerda-Alberich L, Mahmood F, Kather JN. Artificial intelligence agents in cancer research and oncology. Nat Rev Cancer. Springer Science and Business Media LLC; 2026 Apr;26(4):256–269. PMID: 41526721

4. Liu F, Beck S, Yang L, Luo H, Zhang K. Advancing AI for multi-omics and clinical data integration in basic and translational cancer research. Nat Rev Cancer. Springer Science and Business Media LLC; 2026 July;26(7):497–512. PMID: 42014628

5. Hager P, Jungmann F, Holland R, Bhagat K, Hubrecht I, Knauer M, Vielhauer J, Makowski M, Braren R, Kaissis G, Rueckert D. Evaluation and mitigation of the limitations of large language models in clinical decision-making. Nat Med. Springer Science and Business Media LLC; 2024 Sept;30(9):2613–2622. PMCID: PMC11405275

6. Dobbins N, Xiong C, Lan K, Yetisgen M. Large language model-based agents for automated research reproducibility: An exploratory study in Alzheimer’s disease [Internet]. arXiv [cs.CL]. 2025. Available from: 10.48550/arXiv.2505.23852

7. Huang K, Zhang S, Wang H, Qu Y, Lu Y, Li R, Roohani Y, Qiu L, Cao S, Li G, Zhang J, Yin D, Wierenga R, Kavi D, Liu S, She T, Marwaha S, Carter JN, Zhou X, Wheeler MT, Bernstein JA, Wang M, He P, Zhou J, Snyder MP, Cong L, Regev A, Leskovec J. Autonomous biomedical research with an artificial intelligence agent. Science. American Association for the Advancement of Science (AAAS); 2026 July 9;(eadz4351):eadz4351. PMID: 42424436

8. Gottweis J, Weng WH, Daryin A, Tu T, Sirkovic P, Myaskovsky A, Glowaty G, Weissenberger F, Orlandi A, Popovici D, Palepu A, Rong K, Tanno R, Saab K, Zhang F, Blum J, Carroll A, Kulkarni K, Tomašev N, Zverinski D, Rendulic I, Vedadi E, Hasler F, Rimanic L, Boia M, Budiselic I, Feinstein B, Bellaiche M, Sheffer T, Freyberg J, Ratcliff J, Bertolli O, Chou K, Hassidim A, Gokturk B, Vahdat A, Guan Y, Dhillon V, Vaishnav ED, Lee B, Costa TRD, Penadés JR, Peltz G, Matias Y, Manyika J, Hassabis D, Xu Y, Kohli P, Pawlosky A, Karthikesalingam A, Natarajan V. Accelerating scientific discovery with Co- Scientist. Nature. Springer Science and Business Media LLC; 2026 July;655(8122):487–496. PMID: 42156544

9. Backenroth D, Snider J, Shen R, Seshan V, Castellanos E, McCusker M, Feuchtbaum D, Gönen M, Sarkar S. Accounting for Delayed Entry in Analyses of Overall Survival in Clinico-Genomic Databases. Cancer Epidemiol Biomarkers Prev. 2022 Jan 13;1–7. PMID: 35027431

10. Lavery JA, Lepisto EM, Brown S, Rizvi H, McCarthy C, LeNoue-Newton M, Yu C, Lee J, Guo X, Yu T, Rudolph J, Sweeney S, AACR Project GENIE Consortium, Park BH, Warner JL, Bedard PL, Riely G, Schrag D, Panageas KS. A Scalable Quality Assurance Process for Curating Oncology Electronic Health Records: The Project GENIE Biopharma Collaborative Approach. JCO Clin Cancer Inform. 2022 Feb;6:e2100105. PMCID: PMC8863125

11. containers, McVittie S, Larsson A, Ospite A, Walters C, Jorge JP, de Vlieger S, Wick S, Overbruck D, Srivastava V, Diakhaté F. bubblewrap: Low-level unprivileged sandboxing tool used by Flatpak and similar projects [Internet]. Github; [cited 2026 Dec 6]. Available from: https://github.com/containers/bubblewrap

12. Bai Y, Kadavath S, Kundu S, Askell A, Kernion J, Jones A, Chen A, Goldie A, Mirhoseini A, McKinnon C, Chen C, Olsson C, Olah C, Hernandez D, Drain D, Ganguli D, Li D, Tran- Johnson E, Perez E, Kerr J, Mueller J, Ladish J, Landau J, Ndousse K, Lukosuite K, Lovitt L, Sellitto M, Elhage N, Schiefer N, Mercado N, DasSarma N, Lasenby R, Larson R, Ringer S, Johnston S, Kravec S, El Showk S, Fort S, Lanham T, Telleen-Lawton T, Conerly T, Henighan T, Hume T, Bowman SR, Hatfield-Dodds Z, Mann B, Amodei D, Joseph N, McCandlish S, Brown T, Kaplan J. Constitutional AI: Harmlessness from AI Feedback [Internet]. arXiv [cs.CL]. 2022. Available from: 10.48550/arXiv.2212.08073

13. Gemini Team, Anil R, Borgeaud S, Alayrac JB, Yu J, Soricut R, Schalkwyk J, Dai AM, Hauth A, Millican K, Silver D, Johnson M, Antonoglou I, Schrittwieser J, Glaese A, Chen J, Pitler E, Lillicrap T, Lazaridou A, Firat O, Molloy J, Isard M, Barham PR, Hennigan T, Lee B, Viola F, Reynolds M, Xu Y, Doherty R, Collins E, Meyer C, Rutherford E, Moreira E, Ayoub K, Goel M, Krawczyk J, Du C, Chi E, Cheng HT, Ni E, Shah P, Kane P, Chan B, Faruqui M, Severyn A, Lin H, Li Y, Cheng Y, Ittycheriah A, Mahdieh M, Chen M, Sun P, Tran D, Bagri S, Lakshminarayanan B, Liu J, Orban A, Güra F, Zhou H, Song X, Boffy A, Ganapathy H, Zheng S, Choe H, Weisz Á, Zhu T, Lu Y, Gopal S, Kahn J, Kula M, Pitman J, Shah R, Taropa E, Merey MA, Baeuml M, Chen Z, Shafey LE, Zhang Y, Sercinoglu O, Tucker G, Piqueras E, Krikun M, Barr I, Savinov N, Danihelka I, Roelofs B, White A, Andreassen A, von Glehn T, Yagati L, Kazemi M, Gonzalez L, Khalman M, Sygnowski J, Frechette A, Smith C, Culp L, Proleev L, Luan Y, Chen X, Lottes J, Schucher N, Lebron F, Rrustemi A, Clay N, Crone P, Kocisky T, Zhao J, Perz B, Yu D, Howard H, Bloniarz A, Rae JW, Lu H, Sifre L, Maggioni M, Alcober F, Garrette D, Barnes M, Thakoor S, Austin J, Barth-Maron G, Wong W, Joshi R, Chaabouni R, Fatiha D, Ahuja A, Tomar GS, Senter E, Chadwick M, Kornakov I, Attaluri N, Iturrate I, Liu R, Li Y, Cogan S, Chen J, Jia C, Gu C, Zhang Q, Grimstad J, Hartman AJ, Garcia X, Pillai TS, Devlin J, Laskin M, Casas D de L, Valter D, Tao C, Blanco L, Badia AP, Reitter D, Chen M, Brennan J, Rivera C, Brin S, Iqbal S, Surita G, Labanowski J, Rao A, Winkler S, Parisotto E, Gu Y, Olszewska K, Addanki R, Miech A, Louis A, Teplyashin D, Brown G, Catt E, Balaguer J, Xiang J, Wang P, Ashwood Z, Briukhov A, Webson A, Ganapathy S, Sanghavi S, Kannan A, Chang MW, Stjerngren A, Djolonga J, Sun Y, Bapna A, Aitchison M, Pejman P, Michalewski H, Yu T, Wang C, Love J, Ahn J, Bloxwich D, Han K, Humphreys P, Sellam T, Bradbury J, Godbole V, Samangooei S, Damoc B, Kaskasoli A, Arnold SMR, Vasudevan V, Agrawal S, Riesa J, Lepikhin D, Tanburn R, Srinivasan S, Lim H, Hodkinson S, Shyam P, Ferret J, Hand S, Garg A, Paine TL, Li J, Li Y, Giang M, Neitz A, Abbas Z, York S, Reid M, Cole E, Chowdhery A, Das D, Rogozińska D, Nikolaev V, Sprechmann P, Nado Z, Zilka L, Prost F, He L, Monteiro M, Mishra G, Welty C, Newlan J, Jia D, Allamanis M, Hu CH, de Liedekerke R, Gilmer J, Saroufim C, Rijhwani S, Hou S, Shrivastava D, Baddepudi A, Goldin A, Ozturel A, Cassirer A, Xu Y, Sohn D, Sachan D, Amplayo RK, Swanson C, Petrova D, Narayan S, Guez A, Brahma S, Landon J, Patel M, Zhao R, Villela K, Wang L, Jia W, Rahtz M, Giménez M, Yeung L, Keeling J, Georgiev P, Mincu D, Wu B, Haykal S, Saputro R, Vodrahalli K, Qin J, Cankara Z, Sharma A, Fernando N, Hawkins W, Neyshabur B, Kim S, Hutter A, Agrawal P, Castro-Ros A, van den Driessche G, Wang T, Yang F, Chang SY, Komarek P, McIlroy R, Lučić M, Zhang G, Farhan W, Sharman M, Natsev P, Michel P, Bansal Y, Qiao S, Cao K, Shakeri S, Butterfield C, Chung J, Rubenstein PK, Agrawal S, Mensch A, Soparkar K, Lenc K, Chung T, Pope A, Maggiore L, Kay J, Jhakra P, Wang S, Maynez J, Phuong M, Tobin T, Tacchetti A, Trebacz M, Robinson K, Katariya Y, Riedel S, Bailey P, Xiao K, Ghelani N, Aroyo L, Slone A, Houlsby N, Xiong X, Yang Z, Gribovskaya E, Adler J, Wirth M, Lee L, Li M, Kagohara T, Pavagadhi J, Bridgers S, Bortsova A, Ghemawat S, Ahmed Z, Liu T, Powell R, Bolina V, Iinuma M, Zablotskaia P, Besley J, Chung DW, Dozat T, Comanescu R, Si X, Greer J, Su G, Polacek M, Kaufman RL, Tokumine S, Hu H, Buchatskaya E, Miao Y, Elhawaty M, Siddhant A, Tomasev N, Xing J, Greer C, Miller H, Ashraf S, Roy A, Zhang Z, Ma A, Filos A, Besta M, Blevins R, Klimenko T, Yeh CK, Changpinyo S, Mu J, Chang O, Pajarskas M, Muir C, Cohen V, Lan CL, Haridasan K, Marathe A, Hansen S, Douglas S, Samuel R, Wang M, Austin S, Lan C, Jiang J, Chiu J, Lorenzo JA, Sjösund LL, Cevey S, Gleicher Z, Avrahami T, Boral A, Srinivasan H, Selo V, May R, Aisopos K, Hussenot L, Soares LB, Baumli K, Chang MB, Recasens A, Caine B, Pritzel A, Pavetic F, Pardo F, Gergely A, Frye J, Ramasesh V, Horgan D, Badola K, Kassner N, Roy S, Dyer E, Campos VC, Tomala A, Tang Y, Badawy DE, White E, Mustafa B, Lang O, Jindal A, Vikram S, Gong Z, Caelles S, Hemsley R, Thornton G, Feng F, Stokowiec W, Zheng C, Thacker P, Ünlü Ç, Zhang Z, Saleh M, Svensson J, Bileschi M, Patil P, Anand A, Ring R, Tsihlas K, Vezer A, Selvi M, Shevlane T, Rodriguez M, Kwiatkowski T, Daruki S, Rong K, Dafoe A, FitzGerald N, Gu-Lemberg K, Khan M, Hendricks LA, Pellat M, Feinberg V, Cobon-Kerr J, Sainath T, Rauh M, Hashemi SH, Ives R, Hasson Y, Noland E, Cao Y, Byrd N, Hou L, Wang Q, Sottiaux T, Paganini M, Lespiau JB, Moufarek A, Hassan S, Shivakumar K, van Amersfoort J, Mandhane A, Joshi P, Goyal A, Tung M, Brock A, Sheahan H, Misra V, Li C, Rakićević N, Dehghani M, Liu F, Mittal S, Oh J, Noury S, Sezener E, Huot F, Lamm M, De Cao N, Chen C, Mudgal S, Stella R, Brooks K, Vasudevan G, Liu C, Chain M, Melinkeri N, Cohen A, Wang V, Seymore K, Zubkov S, Goel R, Yue S, Krishnakumaran S, Albert B, Hurley N, Sano M, Mohananey A, Joughin J, Filonov E, Kępa T, Eldawy Y, Lim J, Rishi R, Badiezadegan S, Bos T, Chang J, Jain S, Padmanabhan SGS, Puttagunta S, Krishna K, Baker L, Kalb N, Bedapudi V, Kurzrok A, Lei S, Yu A, Litvin O, Zhou X, Wu Z, Sobell S, Siciliano A, Papir A, Neale R, Bragagnolo J, Toor T, Chen T, Anklin V, Wang F, Feng R, Gholami M, Ling K, Liu L, Walter J, Moghaddam H, Kishore A, Adamek J, Mercado T, Mallinson J, Wandekar S, Cagle S, Ofek E, Garrido G, Lombriser C, Mukha M, Sun B, Mohammad HR, Matak J, Qian Y, Peswani V, Janus P, Yuan Q, Schelin L, David O, Garg A, He Y, Duzhyi O, Älgmyr A, Lottaz T, Li Q, Yadav V, Xu L, Chinien A, Shivanna R, Chuklin A, Li J, Spadine C, Wolfe T, Mohamed K, Das S, Dai Z, He K, von Dincklage D, Upadhyay S, Maurya A, Chi L, Krause S, Salama K, Rabinovitch PG, M PKR, Selvan A, Dektiarev M, Ghiasi G, Guven E, Gupta H, Liu B, Sharma D, Shtacher IH, Paul S, Akerlund O, Aubet FX, Huang T, Zhu C, Zhu E, Teixeira E, Fritze M, Bertolini F, Marinescu LE, Bölle M, Paulus D, Gupta K, Latkar T, Chang M, Sanders J, Wilson R, Wu X, Tan YX, Thiet LN, Doshi T, Lall S, Mishra S, Chen W, Luong T, Benjamin S, Lee J, Andrejczuk E, Rabiej D, Ranjan V, Styrc K, Yin P, Simon J, Harriott MR, Bansal M, Robsky A, Bacon G, Greene D, Mirylenka D, Zhou C, Sarvana O, Goyal A, Andermatt S, Siegler P, Horn B, Israel A, Pongetti F, Chen C Wlouis, Selvatici M, Silva P, Wang K, Tolins J, Guu K, Yogev R, Cai X, Agostini A, Shah M, Nguyen H, Donnaile NÓ, Pereira S, Friso L, Stambler A, Kurzrok A, Kuang C, Romanikhin Y, Geller M, Yan ZJ, Jang K, Lee CC, Fica W, Malmi E, Tan Q, Banica D, Balle D, Pham R, Huang Y, Avram D, Shi H, Singh J, Hidey C, Ahuja N, Saxena P, Dooley D, Potharaju SP, O’Neill E, Gokulchandran A, Foley R, Zhao K, Dusenberry M, Liu Y, Mehta P, Kotikalapudi R, Safranek-Shrader C, Goodman A, Kessinger J, Globen E, Kolhar P, Gorgolewski C, Ibrahim A, Song Y, Eichenbaum A, Brovelli T, Potluri S, Lahoti P, Baetu C, Ghorbani A, Chen C, Crawford A, Pal S, Sridhar M, Gurita P, Mujika A, Petrovski I, Cedoz PL, Li C, Chen S, Santo ND, Goyal S, Punjabi J, Kappaganthu K, Kwak C, Lv P, Velury S, Choudhury H, Hall J, Shah P, Figueira R, Thomas M, Lu M, Zhou T, Kumar C, Jurdi T, Chikkerur S, Ma Y, Yu A, Kwak S, Ähdel V, Rajayogam S, Choma T, Liu F, Barua A, Ji C, Park JH, Hellendoorn V, Bailey A, Bilal T, Zhou H, Khatir M, Sutton C, Rzadkowski W, Macintosh F, Shagin K, Medina P, Liang C, Zhou J, Shah P, Bi Y, Dankovics A, Banga S, Lehmann S, Bredesen M, Lin Z, Hoffmann JE, Lai J, Chung R, Yang K, Balani N, Bražinskas A, Sozanschi A, Hayes M, Alcalde HF, Makarov P, Chen W, Stella A, Snijders L, Mandl M, Kärrman A, Nowak P, Wu X, Dyck A, Vaidyanathan K, R R, Mallet J, Rudominer M, Johnston E, Mittal S, Udathu A, Christensen J, Verma V, Irving Z, Santucci A, Elsayed G, Davoodi E, Georgiev M, Tenney I, Hua N, Cideron G, Leurent E, Alnahlawi M, Georgescu I, Wei N, Zheng I, Scandinaro D, Jiang H, Snoek J, Sundararajan M, Wang X, Ontiveros Z, Karo I, Cole J, Rajashekhar V, Tumeh L, Ben-David E, Jain R, Uesato J, Datta R, Bunyan O, Wu S, Zhang J, Stanczyk P, Zhang Y, Steiner D, Naskar S, Azzam M, Johnson M, Paszke A, Chiu CC, Elias JS, Mohiuddin A, Muhammad F, Miao J, Lee A, Vieillard N, Park J, Zhang J, Stanway J, Garmon D, Karmarkar A, Dong Z, Lee J, Kumar A, Zhou L, Evens J, Isaac W, Irving G, Loper E, Fink M, Arkatkar I, Chen N, Shafran I, Petrychenko I, Chen Z, Jia J, Levskaya A, Zhu Z, Grabowski P, Mao Y, Magni A, Yao K, Snaider J, Casagrande N, Palmer E, Suganthan P, Castaño A, Giannoumis I, Kim W, Rybiński M, Sreevatsa A, Prendki J, Soergel D, Goedeckemeyer A, Gierke W, Jafari M, Gaba M, Wiesner J, Wright DG, Wei Y, Vashisht H, Kulizhskaya Y, Hoover J, Le M, Li L, Iwuanyanwu C, Liu L, Ramirez K, Khorlin A, Cui A, Lin T, Wu M, Aguilar R, Pallo K, Chakladar A, Perng G, Abellan EA, Zhang M, Dasgupta I, Kushman N, Penchev I, Repina A, Wu X, van der Weide T, Ponnapalli P, Kaplan C, Simsa J, Li S, Dousse O, Yang F, Piper J, Ie N, Pasumarthi R, Lintz N, Vijayakumar A, Andor D, Valenzuela P, Lui M, Paduraru C, Peng D, Lee K, Zhang S, Greene S, Nguyen DD, Kurylowicz P, Hardin C, Dixon L, Janzer L, Choo K, Feng Z, Zhang B, Singhal A, Du D, McKinnon D, Antropova N, Bolukbasi T, Keller O, Reid D, Finchelstein D, Raad MA, Crocker R, Hawkins P, Dadashi R, Gaffney C, Franko K, Bulanova A, Leblond R, Chung S, Askham H, Cobo LC, Xu K, Fischer F, Xu J, Sorokin C, Alberti C, Lin CC, Evans C, Dimitriev A, Forbes H, Banarse D, Tung Z, Omernick M, Bishop C, Sterneck R, Jain R, Xia J, Amid E, Piccinno F, Wang X, Banzal P, Mankowitz DJ, Polozov A, Krakovna V, Brown S, Bateni M, Duan D, Firoiu V, Thotakuri M, Natan T, Geist M, Girgin ST, Li H, Ye J, Roval O, Tojo R, Kwong M, Lee-Thorp J, Yew C, Sinopalnikov D, Ramos S, Mellor J, Sharma A, Wu K, Miller D, Sonnerat N, Vnukov D, Greig R, Beattie J, Caveness E, Bai L, Eisenschlos J, Korchemniy A, Tsai T, Jasarevic M, Kong W, Dao P, Zheng Z, Liu F, Yang F, Zhu R, Teh TH, Sanmiya J, Gladchenko E, Trdin N, Toyama D, Rosen E, Tavakkol S, Xue L, Elkind C, Woodman O, Carpenter J, Papamakarios G, Kemp R, Kafle S, Grunina T, Sinha R, Talbert A, Wu D, Owusu-Afriyie D, Du C, Thornton C, Pont-Tuset J, Narayana P, Li J, Fatehi S, Wieting J, Ajmeri O, Uria B, Ko Y, Knight L, Héliou A, Niu N, Gu S, Pang C, Li Y, Levine N, Stolovich A, Santamaria- Fernandez R, Goenka S, Yustalim W, Strudel R, Elqursh A, Deck C, Lee H, Li Z, Levin K, Hoffmann R, Holtmann-Rice D, Bachem O, Arora S, Koh C, Yeganeh SH, Põder S, Tariq M, Sun Y, Ionita L, Seyedhosseini M, Tafti P, Liu Z, Gulati A, Liu J, Ye X, Chrzaszcz B, Wang L, Sethi N, Li T, Brown B, Singh S, Fan W, Parisi A, Stanton J, Koverkathu V, Choquette-Choo CA, Li Y, Lu TJ, Ittycheriah A, Shroff P, Varadarajan M, Bahargam S, Willoughby R, Gaddy D, Desjardins G, Cornero M, Robenek B, Mittal B, Albrecht B, Shenoy A, Moiseev F, Jacobsson H, Ghaffarkhah A, Rivière M, Walton A, Crepy C, Parrish A, Zhou Z, Farabet C, Radebaugh C, Srinivasan P, van der Salm C, Fidjeland A, Scellato S, Latorre-Chimoto E, Klimczak-Plucińska H, Bridson D, de Cesare D, Hudson T, Mendolicchio P, Walker L, Morris A, Mauger M, Guseynov A, Reid A, Odoom S, Loher L, Cotruta V, Yenugula M, Grewe D, Petrushkina A, Duerig T, Sanchez A, Yadlowsky S, Shen A, Globerson A, Webb L, Dua S, Li D, Bhupatiraju S, Hurt D, Qureshi H, Agarwal A, Shani T, Eyal M, Khare A, Belle SR, Wang L, Tekur C, Kale MS, Wei J, Sang R, Saeta B, Liechty T, Sun Y, Zhao Y, Lee S, Nayak P, Fritz D, Vuyyuru MR, Aslanides J, Vyas N, Wicke M, Ma X, Eltyshev E, Martin N, Cate H, Manyika J, Amiri K, Kim Y, Xiong X, Kang K, Luisier F, Tripuraneni N, Madras D, Guo M, Waters A, Wang O, Ainslie J, Baldridge J, Zhang H, Pruthi G, Bauer J, Yang F, Mansour R, Gelman J, Xu Y, Polovets G, Liu J, Cai H, Chen W, Sheng X, Xue E, Ozair S, Angermueller C, Li X, Sinha A, Wang W, Wiesinger J, Koukoumidis E, Tian Y, Iyer A, Gurumurthy M, Goldenson M, Shah P, Blake MK, Yu H, Urbanowicz A, Palomaki J, Fernando C, Durden K, Mehta H, Momchev N, Rahimtoroghi E, Georgaki M, Raul A, Ruder S, Redshaw M, Lee J, Zhou D, Jalan K, Li D, Hechtman B, Schuh P, Nasr M, Milan K, Mikulik V, Franco J, Green T, Nguyen N, Kelley J, Mahendru A, Hu A, Howland J, Vargas B, Hui J, Bansal K, Rao V, Ghiya R, Wang E, Ye K, Sarr JM, Preston MM, Elish M, Li S, Kaku A, Gupta J, Pasupat I, Juan DC, Someswar M, M. T, Chen X, Amini A, Fabrikant A, Chu E, Dong X, Muthal A, Buthpitiya S, Jauhari S, Hua N, Khandelwal U, Hitron A, Ren J, Rinaldi L, Drath S, Dabush A, Jiang NJ, Godhia H, Sachs U, Chen A, Fan Y, Taitelbaum H, Noga H, Dai Z, Wang J, Liang C, Hamer J, Ferng CS, Elkind C, Atias A, Lee P, Listík V, Carlen M, van de Kerkhof J, Pikus M, Zaher K, Müller P, Zykova S, Stefanec R, Gatsko V, Hirnschall C, Sethi A, Xu XF, Ahuja C, Tsai B, Stefanoiu A, Feng B, Dhandhania K, Katyal M, Gupta A, Parulekar A, Pitta D, Zhao J, Bhatia V, Bhavnani Y, Alhadlaq O, Li X, Danenberg P, Tu D, Pine A, Filippova V, Ghosh A, Limonchik B, Urala B, Lanka CK, Clive D, Sun Y, Li E, Wu H, Hongtongsak K, Li I, Thakkar K, Omarov K, Majmundar K, Alverson M, Kucharski M, Patel M, Jain M, Zabelin M, Pelagatti P, Kohli R, Kumar S, Kim J, Sankar S, Shah V, Ramachandruni L, Zeng X, Bariach B, Weidinger L, Vu T, Andreev A, He A, Hui K, Kashem S, Subramanya A, Hsiao S, Hassabis D, Kavukcuoglu K, Sadovsky A, Le Q, Strohman T, Wu Y, Petrov S, Dean J, Vinyals O. Gemini: A family of highly capable multimodal models [Internet]. arXiv [cs.CL]. 2023 [cited 2024 Sept 16]. Available from: http://arxiv.org/abs/2312.11805

14. Radford A, Narasimhan K, Salimans T, Sutskever I. Improving language understanding by generative pre-training [Internet]. [cited 2026 Sept 5]. Available from: https://cdn.openai.com/research-covers/language-unsupervised/language_understanding_paper.pdf

15. [Cited 2026 Dec 6]. Available from: https://research.meta.ai/blog/muse-ember

16. On the Design of Qwen3.8-Next Architecture: Evaluation, Efficiency, and Training Stability.

17. Gemma Team: Sherif El Abd, Aggarwal V, Algayres R, Andreev A, Bachem O, Ballantyne I, Brick C, Cărbune V, Casbon M, Chaturvedi M, Chawla A, Cotruta V, Coucke A, Culliton P, Dadashi R, Dixon L, Elhawaty M, Evci U, Farabet C, Ferret J, Galgani F, Girgin S, Grill JB, Grootendorst M, Guo J, Hardin C, He Y, Hernandez SM, Homburger O, Hussenot L, Ji J, Joulin A, Kamath A, Kassraie P, Lacombe O, Lahoti P, Liu G, Martins G, Martins L, Matejovicova T, Merhej R, Momchev N, Mondal S, Mullins R, Panyam SR, Pathak S, Perrin S, Pinto AS, Pot E, Pouget A, Ramé A, Ramos S, Reid D, Rim D, Rivière M, Roth K, Rouillard L, Sanseviero O, Sessa PG, Settle S, Sinopalnikov D, Smoot S, Stanczyk P, Steiner A, Stewart L, Tolstikhin I, Tschannen M, Tsitsulin A, Vieillard N, Wu R, Xu P, Yang H, Yvinec E, Zhang B, Zhang L, Zou J, Aagnes N, Abdelhamed A, Adamek J, Agrawal S, Agrawal S, Alabdulmohsin I, Alayrac JB, Alon U, Amarnath C, Anand A, Anastasiou C, Ariafar S, Aubet FX, Axiotis K, Barbero F, Barral J, Bendebury A, Bergmann U, Bileschi S, Black K, Blondel M, Borgeaud S, Bražinskas A, Burnell R, Busa-Fekete R, Cai M, Calandriello D, Cameron G, Caucheteux C, Chaabouni R, Chadha G, Chan J, Chen BJ, Chen J, Chen L, Chen X, Cheng D, Chien TH, Chinaev N, Chou Y, Chu Z, Coleman B, Consul P, Conway-Rahman S, Crowell S, Cutler D, Dani V, Daruki S, Das A, Deutsch D, Dikkala N, Ding L, Ding Q, Dodhia S, Donhauser K, Doshi T, Dragan A, Druinsky A, Dua S, Egyed Z, Eisenbud D, Eppens D, Fan C, Fatemi B, Fathullah Y, Feinberg V, Ferev M, Flennerhag S, Fujimoto T, Oliveira JG, Galatzer-Levy I, Gante J, Geisler S, Ghosal S, Girgis AM, von Glehn T, Go A, Gokhale A, Grills A, Gu Y, Gupta M, Gupta P, Guruganesh G, Hadsell R, Harkous H, Harlalka J, Hassabis D, Hauth A, Heyward J, Hosseini A, Hsia CY, Hsu IH, Huang X, Huang Y, Hui K, Hutter A, Te I, Iliopoulos F, Jain A, Jawahar G, Ji Z, Jin Q, Johnson M, Joshi K, Kandoor A, Kang WC, Kavukcuoglu K, Kazemi M, Kenealy K, Khalifa A, Kirk P, Korotkov I, Kothawade S, Kovalev V, Kovelamudi N, Kraft A, Kumar R, Kumar V, Kuppam H, Lannin J, Lee CY, Lee S, Lepikhin D, Levkovitch A, Li D, Li Q, Liévin V, Lin E, Lin Z, Liu C, Liu T, Liu T, Liu X, Lobov I, Lunayach M, Ma M, Madan G, Maksai A, Malmi E, Matuszak M, McDuff D, Menghani G, Mikuła M, Mirylenka D, Misiunas K, Misra V, Mitran A, Mohamed K, Mukha M, Noland E, O’Donnell J, O’Donoghue B, Olszewska K, Orlando B, Pan W, Panigrahy R, Parekh U, Perez-Nieves N, Park C, Paskie E, Peng L, Petrini B, Petrov S, Pfeiffer J, Piot B, Plomecka M, Poder S, Ponce O, Pramanik A, Racz D, Rajan A, Ramanovich M, Rao A, Ritter M, Rodrigues V, Rosen E, Rybiński M, Sachdeva N, Sander ME, Sathyanarayana R, Savla S, Schmidgall S, Schuster T, Scrivener G, Seguin B, Sellergren A, Severyn A, Shafran I, Shah D, Shahriari B, Shangguan Y, Shenoy A, Shenoy P, Shivanna R, Sho P, Spangher L, Stokowiec W, Strother T, Su Y, Sun Y, Sundararajan M, Tacchetti A, Taege MH, Tafti P, Tarbouriech J, Tekur C, Thakoor S, Thapa R, Traverse M, Treven L, Tu T, Te Tung C, Ünlü Ç, Veličković P, Venkat MP, Venkatesh SG, Venkiteswaran V, Visin F, Vitvitskyi A, Vodrahalli K, Wang W, Wang X, Warkentin T, Wassenberg J, Wieting J, Wu C, Xiao L, Xu H, Xu Y, Xue F, Yadav A, Yan J, Yang A, Yang L, Yang MH, Ying Z, Yoo JH, Zadimoghaddam M, Zafar S, Zhang F, Zhang J, Zhang J, Zhang X, Zhao C, Zhou D, Zou C. Gemma 4 Technical Report [Internet]. arXiv [cs.CL]. 2026. Available from: 10.48550/arXiv.2607.02770

18. Sellergren A, Kazemzadeh S, Mahvar F, Kiraly A, Traverse M, Kohlberger T, Gao C, Jaroensri R, Xu S, Jamil F, Hughes C, Lau C, Chen J, Yatziv L, Chen T, Sterling B, Baby SA, Baby SM, Lai J, Schmidgall S, Yang L, Chen K, Bjornsson P, Reddy S, Brush R, Philbrick K, Sadjad B, Asiedu M, Mezerreg I, Hu H, Yang H, Tiwari R, Jansen S, Singh P, Kim Y, McDuff D, Kozlowski C, Sico R, Kamath A, Ferret J, Pathak S, Vieillard N, Merhej R, Perrin S, Matejovicova T, Ramé A, Riviere M, Rouillard L, Mesnard T, Cideron G, Grill JB, Ramos S, Yvinec E, Casbon M, Buchatskaya E, Alayrac JB, Lepikhin D, Feinberg V, Borgeaud S, Andreev A, Hardin C, Dadashi R, Hussenot L, Joulin A, Bachem O, Farabet C, Barral J, Warkentin T, Shlens J, Fleet D, Azizi S, Cotruta V, Sanseviero O, Martins G, Kirk P, Rao A, Matias Y, Chou K, Hassidim A, Webster D, Shetty S, Goel K, Liu Y, Kirmizibayrak C, Steiner DF, Pilgrim R, Golden D, Yang L. An open vision-language model for diverse medical applications. Nat Med. Springer Science and Business Media LLC; 2026 Oct;32(10):3695–3704. PMCID: PMC13668717

19. Kwon W, Li Z, Zhuang S, Sheng Y, Zheng L, Yu CH, Gonzalez JE, Zhang H, Stoica I. Efficient memory management for large language model serving with PagedAttention [Internet]. arXiv [cs.LG]. 2023. Available from: http://arxiv.org/abs/2309.06180

20. de Bruijn I, Kundra R, Mastrogiacomo B, Tran TN, Sikina L, Mazor T, Li X, Ochoa A, Zhao G, Lai B, Abeshouse A, Baiceanu D, Ciftci E, Dogrusoz U, Dufilie A, Erkoc Z, Garcia Lara E, Fu Z, Gross B, Haynes C, Heath A, Higgins D, Jagannathan P, Kalletla K, Kumari P, Lindsay J, Lisman A, Leenknegt B, Lukasse P, Madela D, Madupuri R, van Nierop P, Plantalech O, Quach J, Resnick AC, Rodenburg SYA, Satravada BA, Schaeffer F, Sheridan R, Singh J, Sirohi R, Sumer SO, van Hagen S, Wang A, Wilson M, Zhang H, Zhu K, Rusk N, Brown S, Lavery JA, Panageas KS, Rudolph JE, LeNoue-Newton ML, Warner JL, Guo X, Hunter-Zinck H, Yu TV, Pilai S, Nichols C, Gardos SM, Philip J, AACR Project GENIE BPC Core Team, AACR Project GENIE Consortium, Kehl KL, Riely GJ, Schrag D, Lee J, Fiandalo MV, Sweeney SM, Pugh TJ, Sander C, Cerami E, Gao J, Schultz N. Analysis and visualization of longitudinal genomic and clinical data from the AACR Project GENIE Biopharma Collaborative in cBioPortal. Cancer Res. American Association for Cancer Research (AACR); 2023 Dec 1;83(23):3861–3867. PMCID: PMC10690089

21. Moons P, Dou B, Desmedt CP. Google’s AI co-scientist and OpenAI’s deep research: new partners in health research? Eur J Cardiovasc Nurs. Oxford University Press (OUP); 2025 July 21;24(5):800–807. PMID: 40678974

22. Gemma Team, Mesnard T, Hardin C, Dadashi R, Bhupatiraju S, Pathak S, Sifre L, Rivière M, Kale MS, Love J, Tafti P, Hussenot L, Sessa PG, Chowdhery A, Roberts A, Barua A, Botev A, Castro-Ros A, Slone A, Héliou A, Tacchetti A, Bulanova A, Paterson A, Tsai B, Shahriari B, Lan CL, Choquette-Choo CA, Crepy C, Cer D, Ippolito D, Reid D, Buchatskaya E, Ni E, Noland E, Yan G, Tucker G, Muraru GC, Rozhdestvenskiy G, Michalewski H, Tenney I, Grishchenko I, Austin J, Keeling J, Labanowski J, Lespiau JB, Stanway J, Brennan J, Chen J, Ferret J, Chiu J, Mao-Jones J, Lee K, Yu K, Millican K, Sjoesund LL, Lee L, Dixon L, Reid M, Mikuła M, Wirth M, Sharman M, Chinaev N, Thain N, Bachem O, Chang O, Wahltinez O, Bailey P, Michel P, Yotov P, Chaabouni R, Comanescu R, Jana R, Anil R, McIlroy R, Liu R, Mullins R, Smith SL, Borgeaud S, Girgin S, Douglas S, Pandya S, Shakeri S, De S, Klimenko T, Hennigan T, Feinberg V, Stokowiec W, Chen YH, Ahmed Z, Gong Z, Warkentin T, Peran L, Giang M, Farabet C, Vinyals O, Dean J, Kavukcuoglu K, Hassabis D, Ghahramani Z, Eck D, Barral J, Pereira F, Collins E, Joulin A, Fiedel N, Senter E, Andreev A, Kenealy K. Gemma: Open models based on Gemini research and technology [Internet]. arXiv [cs.CL]. 2024. Available from: 10.48550/arXiv.2403.08295

23. Brown S, Lavery JA, Shen R, Martin AS, Kehl KL, Sweeney SM, Lepisto EM, Rizvi H, McCarthy CG, Schultz N, Warner JL, Park BH, Bedard PL, Riely GJ, Schrag D, Panageas KS, AACR Project GENIE Consortium. Implications of Selection Bias Due to Delayed Study Entry in Clinical Genomic Studies. JAMA Oncol. 2022 Feb 1;8(2):287–291. PMCID: PMC9190030

