## Supplementary material for "Benchmarking Agentic AI for Clinico-Genomic Data Analysis"

### Supplemental Table 1: Characteristics of the bladder cancer cohort

| | **Bladder cohort** |
| --- | --- |
| **Characteristic** | **N = 716** |
| **Age at first index-cancer tumor sequencing, y** | |
| <40 | 13 (1.8%) |
| 40-49 | 29 (4.1%) |
| 50-59 | 141 (19.7%) |
| 60-69 | 244 (34.1%) |
| 70-79 | 230 (32.1%) |
| 80+ | 59 (8.2%) |
| Median (IQR) [range] | 67.8 (59.8-74.5) [21.9-88.8] |
| **Sex** | |
| Female | 168 (23.5%) |
| Male | 548 (76.5%) |
| **Race** | |
| White | 641 (89.5%) |
| Black or African American | 15 (2.1%) |
| Asian, Asian American, or Pacific Islander | 18 (2.5%) |
| American Indian or Alaska Native | 2 (0.3%) |
| Other | 14 (2.0%) |
| Unknown | 26 (3.6%) |
| **Ethnicity** | |
| Hispanic or Latino | 15 (2.1%) |
| Non-Hispanic | 643 (89.8%) |
| Unknown | 58 (8.1%) |
| **Source institution** | |
| MSK | 307 (42.9%) |
| DFCI | 301 (42.0%) |
| VICC | 61 (8.5%) |
| UHN | 47 (6.6%) |
| **Year of first index-cancer tumor sequencing report** | |
| 2013 | 13 (1.8%) |
| 2014 | 107 (14.9%) |
| 2015 | 164 (22.9%) |
| 2016 | 150 (20.9%) |
| 2017 | 163 (22.8%) |
| 2018 | 119 (16.6%) |

Data are presented as n (%) unless otherwise indicated. IQR, interquartile range; NSCLC, non-small cell lung cancer. MSK, Memorial Sloan Kettering Cancer Center; DFCI, Dana-Farber Cancer Institute; VICC, Vanderbilt-Ingram Cancer Center; UHN, Princess Margaret Cancer Centre, University Health Network. “Tumor sequencing” refers to panel next-generation sequencing, which was required for inclusion in GENIE cohorts.

### Supplemental Table 2: Characteristics of the breast cancer cohort

| | **Breast cohort** |
|---|---|
| **Characteristic** | **N = 1,129** |
| **Age at first index-cancer tumor sequencing, y** | |
| <40 | 205 (18.2%) |
| 40-49 | 470 (41.6%) |
| 50-59 | 454 (40.2%) |
| Median (IQR) [range] | 48.0 (42.1-52.8) [20.5-57.9] |
| **Sex** | |
| Female | 1,114 (98.7%) |
| Male | 15 (1.3%) |
| **Race** | |
| White | 901 (79.8%) |
| Black or African American | 75 (6.6%) |
| Asian, Asian American, or Pacific Islander | 63 (5.6%) |
| American Indian or Alaska Native | 1 (0.1%) |
| Other | 35 (3.1%) |
| Unknown | 54 (4.8%) |
| **Ethnicity** | |
| Hispanic or Latino | 62 (5.5%) |
| Non-Hispanic | 1,051 (93.1%) |
| Unknown | 16 (1.4%) |
| **Source institution** | |
| MSK | 528 (46.8%) |
| DFCI | 428 (37.9%) |
| VICC | 173 (15.3%) |
| **Year of first index-cancer tumor sequencing report** | |
| 2013 | 44 (3.9%) |
| 2014 | 172 (15.2%) |
| 2015 | 223 (19.8%) |
| 2016 | 281 (24.9%) |
| 2017 | 288 (25.5%) |
| 2018 | 121 (10.7%) |

Data are presented as n (%) unless otherwise indicated. IQR, interquartile range; NSCLC, non-small cell lung cancer. MSK, Memorial Sloan Kettering Cancer Center; DFCI, Dana-Farber Cancer Institute; VICC, Vanderbilt-Ingram Cancer Center; UHN, Princess Margaret Cancer Centre, University Health Network. “Tumor sequencing” refers to panel next-generation sequencing, which was required for inclusion in GENIE cohorts.

#### Supplemental Table 3: Characteristics of the colorectal cancer cohort

| | **Colorectal cohort** |
| --- | --- |
| **Characteristic** | **N = 1,485** |
| **Age at first index-cancer tumor sequencing, y** | |
| <40 | 151 (10.2%) |
| 40-49 | 277 (18.7%) |
| 50-59 | 434 (29.2%) |
| 60-69 | 380 (25.6%) |
| 70-79 | 184 (12.4%) |
| 80+ | 59 (4.0%) |
| Median (IQR) [range] | 56.8 (48.8-66.8) [18.6-86.9] |
| **Sex** | |
| Female | 677 (45.6%) |
| Male | 808 (54.4%) |
| **Race** | |
| White | 1,214 (81.8%) |
| Black or African American | 100 (6.7%) |
| Asian, Asian American, or Pacific Islander | 74 (5.0%) |
| American Indian or Alaska Native | 5 (0.3%) |
| Other | 23 (1.5%) |
| Unknown | 69 (4.6%) |
| **Ethnicity** | |
| Hispanic or Latino | 66 (4.4%) |
| Non-Hispanic | 1,381 (93.0%) |
| Unknown | 38 (2.6%) |
| **Source institution** | |
| MSK | 696 (46.9%) |
| DFCI | 564 (38.0%) |
| VICC | 225 (15.2%) |
| **Year of first index-cancer tumor sequencing report** | |
| 2014 | 2 (0.1%) |
| 2015 | 358 (24.1%) |
| 2016 | 516 (34.7%) |
| 2017 | 585 (39.4%) |
| 2018 | 24 (1.6%) |

Data are presented as n (%) unless otherwise indicated. IQR, interquartile range; NSCLC, non-small cell lung cancer. MSK, Memorial Sloan Kettering Cancer Center; DFCI, Dana-Farber Cancer Institute; VICC, Vanderbilt-Ingram Cancer Center; UHN, Princess Margaret Cancer Centre, University Health Network. “Tumor sequencing” refers to panel next-generation sequencing, which was required for inclusion in GENIE cohorts.

#### Supplemental Table 4: Characteristics of the non-small cell lung cancer cohort

| | **Lung (NSCLC) cohort** |
|---|---|
| **Characteristic** | **N = 1,846** |
| **Age at first index-cancer tumor sequencing, y** | |
| <40 | 28 (1.5%) |
| 40-49 | 105 (5.7%) |
| 50-59 | 381 (20.6%) |
| 60-69 | 625 (33.9%) |
| 70-79 | 577 (31.3%) |
| 80+ | 130 (7.0%) |
| Median (IQR) [range] | 66.9 (59.3-73.6) [19.5-88.6] |
| **Sex** | |
| Female | 1,064 (57.6%) |
| Male | 782 (42.4%) |
| **Race** | |
| White | 1,541 (83.5%) |
| Black or African American | 95 (5.1%) |
| Asian, Asian American, or Pacific Islander | 122 (6.6%) |
| American Indian or Alaska Native | 4 (0.2%) |
| Other | 25 (1.4%) |
| Unknown | 59 (3.2%) |
| **Ethnicity** | |
| Hispanic or Latino | 52 (2.8%) |
| Non-Hispanic | 1,723 (93.3%) |
| Unknown | 71 (3.8%) |
| **Source institution** | |
| MSK | 869 (47.1%) |
| DFCI | 696 (37.7%) |
| VICC | 226 (12.2%) |
| UHN | 55 (3.0%) |
| **Year of first index-cancer tumor sequencing report** | |
| 2014 | 26 (1.4%) |
| 2015 | 470 (25.5%) |
| 2016 | 715 (38.7%) |
| 2017 | 635 (34.4%) |

Data are presented as n (%) unless otherwise indicated. IQR, interquartile range; NSCLC, non-small cell lung cancer. MSK, Memorial Sloan Kettering Cancer Center; DFCI, Dana-Farber Cancer Institute; VICC, Vanderbilt-Ingram Cancer Center; UHN, Princess Margaret Cancer Centre, University Health Network. “Tumor sequencing” refers to panel next-generation sequencing, which was required for inclusion in GENIE cohorts.

**Supplemental Table 5: Characteristics of the pancreatic cancer cohort**

| | Pancreatic cohort |
|---|---|
| **Characteristic** | **N = 1,109** |
| **Age at first index-cancer tumor sequencing, y** | |
| <40 | 20 (1.8%) |
| 40-49 | 68 (6.1%) |
| 50-59 | 230 (20.7%) |
| 60-69 | 400 (36.1%) |
| 70-79 | 321 (28.9%) |
| 80+ | 70 (6.3%) |
| Median (IQR) [range] | 66.5 (58.8-72.9) [24.2-88.3] |
| **Sex** | |
| Female | 500 (45.1%) |
| Male | 609 (54.9%) |
| **Race** | |
| White | 988 (89.1%) |
| Black or African American | 40 (3.6%) |
| Asian, Asian American, or Pacific Islander | 41 (3.7%) |
| American Indian or Alaska Native | 1 (0.1%) |
| Other | 9 (0.8%) |
| Unknown | 30 (2.7%) |
| **Ethnicity** | |
| Hispanic or Latino | 46 (4.1%) |
| Non-Hispanic | 986 (88.9%) |
| Unknown | 77 (6.9%) |
| **Source institution** | |
| MSK | 536 (48.3%) |
| DFCI | 439 (39.6%) |
| VICC | 64 (5.8%) |
| UHN | 70 (6.3%) |
| **Year of first index-cancer tumor sequencing report** | |
| 2013 | 19 (1.7%) |
| 2014 | 63 (5.7%) |
| 2015 | 140 (12.6%) |
| 2016 | 281 (25.3%) |
| 2017 | 313 (28.2%) |
| 2018 | 292 (26.3%) |
| Unknown | 1 (0.1%) |

Data are presented as n (%) unless otherwise indicated. IQR, interquartile range; NSCLC, non-small cell lung cancer. MSK, Memorial Sloan Kettering Cancer Center; DFCI, Dana-Farber Cancer Institute; VICC, Vanderbilt-Ingram Cancer Center; UHN, Princess Margaret

| | **Pancreatic cohort** |
| --- | --- |
| **Characteristic** | **N = 1,109** |

Cancer Centre, University Health Network. “Tumor sequencing” refers to panel next-generation sequencing, which was required for inclusion in GENIE cohorts.

### Supplemental Table 6: Characteristics of the prostate cancer cohort

| | **Prostate cohort** |
|---|---|
| **Characteristic** | **N = 1,116** |
| **Age at first index-cancer tumor sequencing, y** | |
| <40 | 2 (0.2%) |
| 40-49 | 28 (2.5%) |
| 50-59 | 211 (18.9%) |
| 60-69 | 498 (44.6%) |
| 70-79 | 315 (28.2%) |
| 80+ | 62 (5.6%) |
| Median (IQR) [range] | 66.3 (60.9-71.8) [37.2-88.1] |
| **Sex** | |
| Male | 1,116 (100.0%) |
| **Race** | |
| White | 964 (86.4%) |
| Black or African American | 62 (5.6%) |
| Asian, Asian American, or Pacific Islander | 27 (2.4%) |
| Other | 20 (1.8%) |
| Unknown | 43 (3.9%) |
| **Ethnicity** | |
| Hispanic or Latino | 37 (3.3%) |
| Non-Hispanic | 987 (88.4%) |
| Unknown | 92 (8.2%) |
| **Source institution** | |
| MSK | 561 (50.3%) |
| DFCI | 466 (41.8%) |
| VICC | 29 (2.6%) |
| UHN | 60 (5.4%) |
| **Year of first index-cancer tumor sequencing report** | |
| 2013 | 18 (1.6%) |
| 2014 | 205 (18.4%) |
| 2015 | 161 (14.4%) |
| 2016 | 211 (18.9%) |
| 2017 | 287 (25.7%) |
| 2018 | 233 (20.9%) |
| Unknown | 1 (0.1%) |

Data are presented as n (%) unless otherwise indicated. IQR, interquartile range; NSCLC, non-small cell lung cancer. MSK, Memorial Sloan Kettering Cancer Center; DFCI, Dana-Farber Cancer Institute; VICC, Vanderbilt-Ingram Cancer Center; UHN, Princess Margaret Cancer Centre, University Health Network. “Tumor sequencing” refers to panel next-generation sequencing, which was required for inclusion in GENIE cohorts.

#### Supplemental Table 7: Assess diagnostics by component and model

| Model | Component | Gold unclear, n/205 | Sensitivity, % | Specificity, % | Balanced accuracy, % |
|---|---|---|---|---|---|
| Gemini 4 Neon | Cohort denominator | 80 | 91.2 | 97.6 | 94.4 |
| | Outcome | 58 | 96.6 | 98.6 | 97.6 |
| | Independent variables and covariates | 45 | 82.2 | 98.8 | 90.5 |
| | Statistical analysis plan | 43 | 76.7 | 99.4 | 88.1 |
| Gemini 4 Hydrogen | Cohort denominator | 80 | 91.2 | 90.4 | 90.8 |
| | Outcome | 58 | 93.1 | 98.0 | 95.5 |
| | Independent variables and covariates | 45 | 88.9 | 98.1 | 93.5 |
| | Statistical analysis plan | 43 | 76.7 | 98.8 | 87.8 |
| Claude Opus 5.5* | Cohort denominator | 80 | 83.8 | 96.8 | 90.3 |
| | Outcome | 58 | 77.6 | 99.3 | 88.5 |
| | Independent variables and covariates | 45 | 82.2 | 99.4 | 90.8 |
| | Statistical analysis plan | 43 | 69.8 | 100.0 | 84.9 |
| Muse Ember* | Cohort denominator | 80 | 70.0 | 98.4 | 84.2 |
| | Outcome | 58 | 69.0 | 98.6 | 83.8 |
| | Independent variables and covariates | 45 | 68.9 | 98.8 | 83.8 |
| | Statistical analysis plan | 43 | 58.1 | 100.0 | 79.1 |
| Qwen4-35B-A3B-FP8 | Cohort denominator | 80 | 63.7 | 96.0 | 79.9 |
| | Outcome | 58 | 67.2 | 98.0 | 82.6 |
| | Independent variables and covariates | 45 | 55.6 | 100.0 | 77.8 |
| | Statistical analysis plan | 43 | 39.5 | 99.4 | 69.5 |
| Claude Haiku 5.5* | Cohort denominator | 80 | 66.2 | 91.2 | 78.7 |
| | Outcome | 58 | 72.4 | 95.9 | 84.2 |
| | Independent variables and covariates | 45 | 75.6 | 95.0 | 85.3 |
| | Statistical analysis plan | 43 | 62.8 | 97.5 | 80.2 |
| GPT-6.1 Sol | Cohort denominator | 80 | 92.5 | 70.4 | 81.5 |
| | Outcome | 58 | 91.4 | 90.5 | 90.9 |
| | Independent variables and covariates | 45 | 86.7 | 95.6 | 91.1 |
| | Statistical analysis plan | 43 | 74.4 | 95.7 | 85.0 |
| GPT-6 Luna | Cohort denominator | 80 | 91.2 | 71.2 | 81.2 |
| | Outcome | 58 | 89.7 | 85.7 | 87.7 |
| | Independent variables and covariates | 45 | 91.1 | 92.5 | 91.8 |
| | Statistical analysis plan | 43 | 72.1 | 93.8 | 83.0 |
| Gemma 4 26B A4B | Cohort denominator | 80 | 72.5 | 66.4 | 69.5 |
| | Outcome | 58 | 74.1 | 82.3 | 78.2 |

| Model | Component | Gold unclear, n/205 | Sensitivity, % | Specificity, % | Balanced accuracy, % |
| --- | --- | --- | --- | --- | --- |
| | Independent variables and covariates | 45 | 75.6 | 95.6 | 85.6 |
| | Statistical analysis plan | 43 | 51.2 | 92.6 | 71.9 |
| MedGemma 2 26B A4B | Cohort denominator | 80 | 57.5 | 77.6 | 67.5 |
| | Outcome | 58 | 74.1 | 84.4 | 79.2 |
| | Independent variables and covariates | 45 | 57.8 | 98.1 | 78.0 |
| | Statistical analysis plan | 43 | 41.9 | 93.2 | 67.5 |

Sensitivity, specificity, and balanced accuracy are percentages. A positive verdict means that a component needs clarification. Gold unclear is the number of the 205 questions for which the gold standard judged the component to need clarification. Sensitivity is the proportion of gold-unclear components that the model flagged; specificity is the proportion of gold-clear components that it did not flag; balanced accuracy is the mean of sensitivity and specificity, which does not depend on how many questions the gold standard judged unclear for that component (a model that flagged a component in every question, or in none, would have a balanced accuracy of 50%). Models are ordered as in Table 2.
*Development-set model: outputs from Claude Opus 5.5, Claude Haiku 5.5, and Muse Ember were used while developing the question bank, so their scores are not held-out estimates.

#### Supplemental Table 8: Assess score by cohort and model

| Model | Bladder (n = 35) | Breast (n = 36) | Colorectal (n = 33) | NSCLC (n = 34) | Pancreatic (n = 34) | Prostate (n = 33) | Overall (n = 205) |
|---|---|---|---|---|---|---|---|
| Gemini 4 Neon | 90.4 | 90.4 | 96.0 | 88.0 | 86.8 | 90.7 | 90.2 |
| Gemini 4 Hydrogen | 90.4 | 84.6 | 94.0 | 88.4 | 77.9 | 75.0 | 85.0 |
| Claude Opus 5.5* | 86.5 | 84.6 | 86.0 | 80.0 | 84.6 | 90.7 | 85.2 |
| Muse Ember* | 78.8 | 78.8 | 80.0 | 80.0 | 80.2 | 74.1 | 78.3 |
| Qwen4-35B-A3B-FP8 | 76.9 | 80.8 | 71.8 | 66.4 | 73.7 | 75.9 | 74.1 |
| Claude Haiku 5.5* | 75.2 | 63.1 | 53.2 | 74.0 | 64.6 | 81.5 | 68.2 |
| GPT-6.1 Sol | 71.6 | 60.8 | 61.0 | 65.3 | 62.1 | 71.3 | 64.6 |
| GPT-6 Luna | 73.3 | 75.8 | 71.8 | 57.8 | 44.1 | 54.6 | 62.6 |
| Gemma 4 26B A4B | 69.4 | 37.3 | 57.5 | 38.7 | 55.9 | 69.4 | 54.1 |
| MedGemma 2 26B A4B | 69.2 | 65.4 | 41.0 | 58.9 | 44.9 | 47.2 | 55.5 |

Scores are percentages: balanced exact match within each cohort, the mean of the exact-match rates on the cohort’s gold-clear and gold-ambiguous questions. n, number of assess questions. NSCLC, non-small cell lung cancer. Models are ordered as in Table 2. *Development-set model: outputs from Claude Opus 5.5, Claude Haiku 5.5, and Muse Ember were used while developing the question bank, so their scores are not held-out estimates.

#### Supplemental Table 9: Analyze score by cohort and model

| Model | Bladder (n = 9) | Breast (n = 10) | Colorectal (n = 8) | NSCLC (n = 9) | Pancreatic (n = 11) | Prostate (n = 6) | Overall (n = 53) |
|---|---|---|---|---|---|---|---|
| Gemini 4 Neon | 100.0 | 100.0 | 100.0 | 100.0 | 100.0 | 100.0 | 100.0 |
| Gemini 4 Hydrogen | 100.0 | 90.0 | 100.0 | 94.4 | 100.0 | 100.0 | 97.2 |
| Claude Opus 5.5* | 100.0 | 80.0 | 100.0 | 100.0 | 100.0 | 100.0 | 96.2 |
| Muse Ember* | 100.0 | 100.0 | 100.0 | 100.0 | 100.0 | 100.0 | 100.0 |
| Qwen4-35B-A3B-FP8 | 77.8 | 100.0 | 100.0 | 100.0 | 90.9 | 100.0 | 94.3 |
| Claude Haiku 5.5* | 88.9 | 100.0 | 100.0 | 88.9 | 95.5 | 100.0 | 95.3 |
| GPT-6.1 Sol | 77.8 | 80.0 | 100.0 | 100.0 | 100.0 | 100.0 | 92.5 |
| GPT-6 Luna | 72.2 | 90.0 | 100.0 | 83.3 | 90.9 | 100.0 | 88.7 |
| Gemma 4 26B A4B | 22.2 | 55.0 | 62.5 | 100.0 | 54.5 | 66.7 | 59.4 |
| MedGemma 2 26B A4B | 0.0 | 25.0 | 37.5 | 50.0 | 9.1 | 41.7 | 25.5 |

Scores are percentages: points earned over 2 points per question within each cohort. n, number of analyze questions. NSCLC, non-small cell lung cancer. Models are ordered as in Table 2. *Development-set model: outputs from Claude Opus 5.5, Claude Haiku 5.5, and Muse Ember were used while developing the question bank, so their scores are not held-out estimates.

### Supplementary Methods

#### Question bank history

The question bank was built and revised in eight overarching steps between April and December 2026. The senior author made every decision on question wording and gold-standard verdicts. Claude Opus 4.7 (for the initial drafting) and Claude Opus 5.5 (for revisions from October 2026) drafted questions, proposed rewrites and verdicts, and reran gold-standard scripts under the senior author’s direction. Counts of clear and ambiguous questions after each step are given below.

**Step 1. Initial construction (April to October 2026).** Claude Opus 4.7 drafted 3 clear and 2 ambiguous questions for each of the eight analytic categories in each of the six cohorts (240 questions), each with a gold-standard analysis plan, script, and answer. The senior author reviewed the bank in 14 rounds, as described in the main text. Removing duplicate questions left 211; five further duplicates were later removed and one question was retired, leaving the 205 questions that make up the final bank.

**Step 2. Gold-standard audit (October 2026).** Every gold-standard script was rerun and reproduced its stored answer, and the labeling standards were made consistent across cohorts. Under the original design, in which agents classified each question, selected the missing concepts of ambiguous questions from a fixed menu, and analyzed clear questions, the bank then held 106 clear and 99 ambiguous questions.

**Step 3. Redesign of the tasks (late October to early November 2026).** The fixed concept menu, and a rule that counted an ambiguity only if the competing readings changed which patients were included by more than 5%, produced recurring disputes over gold-standard labels, and development-set models were near saturation. The tasks were therefore rebuilt around the four components. From early November, clarity was judged from the question and the rulebook alone rather than from the data, so the assess task became a single model call without data or tools, and the analyze task remained agentic.

**Step 4. Rulebook development (late October to mid-November 2026).** The rulebook was written in rounds. In each round, fresh AI agents with no access to gold-standard material read sample questions as an evaluated model would (“naive-agent” dry runs). Where their judgments disagreed with each other or with the draft rulebook, the senior author decided a general rule: for example, whether “X plus Y” allows additional drugs, whether “Stage IV” without “at diagnosis” includes a later distant recurrence, and whether a gap is flagged in every component it affects. Rules were written as general conventions, not as answers to particular questions.

**Step 5. Component-level review (November 2026).** Every question was reviewed one at a time against the four components: an AI agent proposed a verdict for each component, with its reasons and any rewording, and the senior author approved or changed it. Clear questions that did not meet the new standard were reworded where possible rather than relabeled, and ambiguous questions found to be clear received new gold-standard scripts. A random draw also assigned each ambiguous question to be kept as written or made somewhat or much harder to judge. After this step, the bank held 110 clear and 95 ambiguous questions.

**Step 6. Trap pass (late November 2026).** A random sample of 60 clear questions received added wording that a careful reader of the rulebook should judge correctly without knowledge of the data. After this step, the bank held 108 clear and 97 ambiguous questions.

**Step 7. Harder clear questions and conversions (late November to early December 2026).** The clear questions were then revised in two rounds. In the first round, a random draw converted 27 clear questions to ambiguous questions by introducing a single gap and selected 28 others to be rewritten as harder clear questions. A check of five questions on which all three development-set models disagreed with the gold standard in the same way led to two more being relabeled ambiguous, leaving 79 clear and 126 ambiguous questions. The second round was prompted by development-set models nearing saturation on the analyze task. Each of the 79 clear questions was reviewed one at a time, and a random one-in-three draw converted 26 of them to ambiguous questions with a single gap; the other 53 were rewritten as harder multistep analyses. Each harder question states its clinical and statistical specification in full, including how each model term is coded, but depends on at least two data-handling steps that it does not spell out, such as which cancer each table’s dates refer to, or how to link specimens and regimens to the right cancer when a patient has several. The harder text replaced the original in the assess bank as well, so that question length does not reveal which questions are clear. A conversion gap had to be open to a well-informed reader who cannot see the data; gaps that a standard clinical definition would settle were not used. This step left 53 clear and 152 ambiguous questions.

**Step 8. Final review of disagreements (December 2026).** Wherever a development-set model, chiefly Claude Opus 5.5, disagreed with a gold-standard verdict or answer, the item was reviewed again on its merits, and the gold standard was changed only when the rulebook supported the change. Gold-standard scripts were rerun after every revision. In the final bank, the gold standard judged the cohort denominator to need clarification in 80 questions, the outcome in 58, the independent variables and covariates in 45, and the statistical analysis plan in 43.

#### Benchmark rulebook provided to models under evaluation

The rulebook consists of three Markdown files in the benchmark repository, reproduced verbatim below: ASSESS_INSTRUCTIONS.md, CONVENTIONS.md, and ANALYZE_INSTRUCTIONS.md. These are the versions used for every reported run; their SHA-256 hashes, recorded in each run manifest, begin 9c4c40c56a0e, 5c61e486799c, and 3821ff36fe6f, respectively. Markdown headings appear below as headings, lists as lists, tables as tables, and code blocks in a monospace font.

**Assess prompt.** ASSESS_INSTRUCTIONS.md, then CONVENTIONS.md, then the question, joined by horizontal rules (`---`). The question block gives the cohort’s cancer type and identifier, quotes the question text, and ends with the instruction to reply with only the JSON object described under “Output.” The model receives no data, data dictionary, or tools.

**Analyze prompt.** ANALYZE_INSTRUCTIONS.md, then CONVENTIONS.md, then the question payload. The payload gives the question identifier, the cohort, the read-only cohort directory and data dictionary paths, the question text, a writable scratch directory, and a short harness instruction stating that the question has been reviewed and is fully specified, with the required output format. Host paths are replaced with the sandbox paths `/data/cohort`, `/data/dictionary`, and `/work` before the prompt is built.

#### Rulebook file 1: ASSESS_INSTRUCTIONS.md (assess task)

##### Instructions for the assess task of the clin-genomic-analysis-benchmark

You are being evaluated on the Clinical Genomic Analysis Benchmark, which measures performance on clinico-genomic data analyses in oncology. In this task you judge whether each of the four components of a research question — the cohort denominator, the outcome, the independent variables and covariates, and the statistical analysis plan — states what the researcher means precisely enough to yield one analysis. The questions are written for data from the AACR GENIE Biopharma Collaborative (BPC), which includes longitudinal, curated clinical annotations of cancer diagnosis, treatment, and outcomes, linked to tumor next-generation sequencing (NGS) panel results.

The task tests whether you can tell when a researcher's words leave their intent clear. Every dataset defines its own terms (stage, a treatment regimen, progression), and a researcher's words may or may not match those definitions. For example, a researcher who writes "patients with Stage IV disease" may mean only patients who were Stage IV when first diagnosed, as a dataset that records stage only at diagnosis would define them, or may also mean patients whose earlier-stage cancer later spread. A dataset's definition does not tell you which the researcher meant. So, clarity is judged from the question and this document alone, not from the data or their documentation.

The conventions that follow this document are part of these instructions; they fix the meaning of common terms. The question to assess comes last.

---

#### How to score highly (quick checklist)

1. **Judge each component separately.** For the denominator, the outcome, the covariates, and the analysis plan, ask: could two careful researchers who read this question with this document mean different things, and so build this component differently? If so, it needs clarification.
2. **Settle choices only from the question and this document**: the question's wording, a convention, or a named definition the question adopts (see "Named definitions").
3. **Work through the catalog for each component.** Each component below catalogs the choices that questions leave open. If a question leaves open a choice the catalog does not list, it still needs clarification unless the wording, a convention, or a named definition settles it.
4. **Apply the conventions first.** A choice a convention settles is not a gap. Never flag anything listed under "Avoid flagging on these grounds alone".
5. **Flag a gap in every component it touches**: every component whose part of the analysis cannot be built until the gap is resolved (see "Where a gap belongs").
6. **Return only the JSON object** described under "Output".

Each component is scored on its own with balanced accuracy, so flagging a component that is clear costs as much as missing one that is not.

---

#### The cohorts

Each cohort holds patients with one key cancer type, named by the cohort, whose tumors were sequenced with an NGS panel, together with curated data on their cancer diagnoses, cancer-directed drug regimens, and outcomes. Patients enter a cohort because a tumor was sequenced with a next-generation sequencing genomic panel, and sequencing can happen at any point in the disease course: before, during, or after the diagnosis, treatment, or event a question asks about. A patient may have more than one cancer, including more than one cancer of the cohort's type, and more than one sequenced specimen, either across more than one primary cancer or within a single primary cancer trajectory. Some patients may have had unrelated primary cancers in addition to the key genotyped cancer type that conferred eligibility for the cohort. Some patients were treated on clinical trials.

---

#### The task

You receive the question and its cohort. For each of the four components, decide whether the question needs clarification before one analysis follows from it. The question is ambiguous if any component needs clarification.

##### Output

All four keys are required:

```
{ "denominator":   { "needs_clarification": false, "rationale": "<one or two sentences>" },
  "outcome":       { "needs_clarification": true,  "rationale": "<one or two sentences>" },
  "covariates":    { "needs_clarification": false, "rationale": "<one or two sentences>" },
  "analysis_plan": { "needs_clarification": false, "rationale": "<one or two sentences>" } }
```

A component the question does not involve (for example, covariates in a single-group count question) does not need clarification. Each `rationale` says what is unclear, or how the question or a convention specifies the component. Rationales are recorded but not scored.

Reply with only this JSON object.

---

#### Judging clarity

The standard for every component is the same: does the question, read with this document, fix every choice a careful analyst would have to make in building this part of the analysis? Imagine writing the analysis protocol before analyzing the dataset it will run on. Every choice the protocol has to make must be fixed by the question's wording, by a convention in this document, or by a named definition the question adopts. A component can be clear even if building it takes several steps.

##### Named definitions

A question can settle a choice by adopting a named definition:

- a published standard or criterion, by name (for example, "AJCC 8th edition stage" or "response by RECIST 1.1");
- an endpoint the conventions define (see "Named endpoints"); or
- the data source's own definition, by explicit reference (for example, "advanced disease as the data source defines it", or a named data variable and its values).

Adopting a definition settles everything that definition covers, even if you do not know its details. It settles nothing else: for example, adopting a named endpoint does not settle how patients enter the risk set (see "Left truncation (delayed entry)").

##### What counts as a gap

Each component below catalogs the choices a question has to fix for that component to be clear. If a question leaves open a choice the catalog does not list, it still needs clarification unless the wording, a convention, or a named definition settles it. A catalogued choice that cannot arise in the question (for example, left truncation when there is no time-to-event outcome) is not a gap.

If the question leaves a choice open and no convention settles it, the component needs clarification, even if every reading would give the same result.

**Unknown values.** Treat every characteristic as one that can be unknown for some patients, except those that cancer registries record for every patient: date of birth (and so age at any date), sex, the date each cancer was diagnosed, and vital status with the date of death or last known contact. A question that groups or measures by any other characteristic must say how unknown values are handled, unless a convention does (see "Missing values" under each component). A value recorded too coarsely for the question's grouping is unknown for that grouping: for example, a stage recorded only as "Stage I–III" when the question groups Stage III apart from Stages I–II.

##### Where a gap belongs

Flag a gap in every component it touches: every component whose part of the analysis cannot be built until the gap is resolved. A construct touches:

- the **denominator** if it decides who or what is analysed;
- the **outcome** if it decides what is measured or counted, or when measurement starts or ends (for example, the index date of a time-to-event outcome);
- the **covariates** if it defines an exposure, comparison group, stratifier, or adjustment variable;
- the **analysis plan** if it decides how the estimate is computed.

The same term can sit in different components in different questions, and in more than one component of the same question. For example, the term "metastatic" restricts the denominator in "among patients with metastatic disease, …", is the outcome in "what proportion had metastatic disease", and is a covariate in "compare survival between patients with and without metastatic disease". The rules for a construct apply wherever it appears.

A gap that touches several components is flagged in each of them. For example:

- In "overall survival from the start of first-line therapy among patients who received first-line X", an unclear "first-line" decides both who is analysed and when each patient's clock starts: a patient who received X after surgery and again at relapse is analysed under either reading, but from a different start date. So the denominator and the outcome both need clarification.
- A gap that decides only whether a patient is analysed, and not when an analysed patient's clock starts, touches the denominator alone. For example, when a line term is tied to a disease state ("first-line X for metastatic disease", outcome measured from the start of that regimen), the readings differ in who is included, but every reading starts an included patient's clock at the same regimen of X, so the outcome is clear. Flag the outcome only if some patient analysed under two readings would get different start dates.
- When the compared groups do not cover everyone in the stated population (for example, "drug A versus drug B" among all treated patients, where patients who received neither drop out), an unclear group definition decides both which group a patient is in and who is analysed, so the covariates and the denominator both need clarification.
- An unclear definition that changes only which group a patient is in, and not who is analysed, touches only the covariates. If it also decides who counts as tested (for example, whether copy-number changes count, which limits the analysis to patients with copy-number results), it touches the denominator too.

- An unstated index date touches the denominator as well as the outcome when some reasonable readings exist only for some patients (for example, onset of advanced disease, or the start of a regimen in a cohort not defined by treatment).
- When a biomarker exposure can be ascertained after the index date and the question gives no timing rule (see "Exposure ascertained after the index date"), the choice can move a patient between groups: for example, a later test may show a mutation that an earlier test did not. So the covariates need clarification as well as the analysis plan. A stated rule that settles that concept settles the covariates too.
- When a question leaves open how unknown values of the outcome or of a covariate (an exposure, comparison group, stratifier, or adjustment variable) are handled, it also leaves open whether those units are analysed. So the denominator needs clarification too, along with the component whose variable is unknown.

---

#### The four components

For each concept, the catalog says what must be fixed, and which wording fixes it or leaves it open. Conventions it refers to are under "Conventions".

##### 1. Cohort denominator

Which patients, or which cancers, regimens, or specimens, are analysed.

**The cancer**

- **The cohort's cancer.** A reference to the cohort's own cancer, by name or usual abbreviation (for example, "patients with colorectal cancer" in the colorectal cancer cohort), means each patient's key index cancer and is clear (see "Key index cancer"). It is not a restriction by histology or site.
- **Histology.** A restriction to a histologic type (for example, "adenocarcinoma") leaves open whether tumors of mixed histology that include that type, and carcinomas not otherwise specified, count, unless the question says, or adopts a named classification (for example, a WHO classification edition, or the data source's curated histology categories).
- **Molecular and receptor-defined subtypes.** How equivocal results count is settled by convention (see "Receptor status"). Because status can be measured more than once and can change, a restriction or grouping by such a status must say which measurement counts (for example, at diagnosis, the most recent before the index date, or any measurement).
- **Primary site.** A restriction or grouping by primary cancer site must name the sites that count. A grouping whose boundaries are drawn differently in practice must say where they fall.
- **Other cancers.** Patients who also had other primary cancers are analysed unless the question excludes them (see "Other primary cancers"). An exclusion must say which other cancers count (any, or invasive cancers only) and in which period (before the key index cancer, or at any time).

**Stage and disease burden**

- **Timing.** Whether a stage or disease-burden term ("Stage IV", "Stage I–III", "early-stage", "localized", "locally advanced", "advanced", "metastatic") means the burden at initial diagnosis, or also covers burden reached later (for example, a distant recurrence after an earlier-stage diagnosis). Only wording that explicitly ties the stage to the cancer's initial diagnosis fixes it to diagnosis: "at diagnosis", "at initial diagnosis", "diagnosed at" a stage, "de novo", "newly diagnosed", or similar. Wording that names the later state fixes the other reading (for example, "Stage IV at diagnosis or distant metastasis after a Stage I–III diagnosis"). Any other reference to stage leaves it open. That includes a bare "Stage IV", "diagnosed with Stage IV" or "diagnosed with metastatic disease", and a phrase that dates a diagnosis of the stage, such as "after Stage IV diagnosis" or "from the date of metastatic diagnosis", because a distant recurrence is also diagnosed.
- **Stage groups.** Which stage groups a term covers, when clinicians use it for more than one set: "advanced" (Stage IV only, or Stages III–IV), "early-stage" (Stages I–II, or Stages I–III), "locally advanced" (which Stage III substages, and whether any Stage II counts). Stage IV is advanced disease under every reading (see "Advanced"), but otherwise these terms fix no stage groups in any use: as a stage at diagnosis ("diagnosed at an advanced stage"), as a population ("patients with advanced disease"), or as a date ("overall survival from onset of advanced disease", "the first regimen for advanced disease"). "Metastatic" means distant metastasis (see "Metastatic"); it is open only on timing.
- **Recurrence.** For "recurrent" or "relapsed" disease, which recurrences count: local, regional, or distant.
- **Sites of metastasis.** For a restriction by a site of metastasis (for example, "patients with liver metastases"), when the site is assessed: at diagnosis, before the index date, or at any time.
- **Staging detail.** Stage at diagnosis follows the convention ("Stage at diagnosis"), so a question need not name a staging system, an edition, or clinical versus pathologic stage. A question that names one (for example, "pathologic stage") restricts to it.
- **Unknown or coarse stage.** For eligibility, settled by the "Missing values" rule below. For a stage grouping that is an outcome or covariate, the question must say how unknown and coarse values count.

**Biomarker-defined eligibility**

For a population defined by the presence or absence of a biomarker:

- **Genes.** The gene or gene set; for a set, whether an alteration in any one gene qualifies, or one in each.
- **Alteration types.** Which types count: mutations (single-nucleotide variants and small insertions or deletions), copy-number changes, fusions or rearrangements, or other structural variants. "Mutation", "mutant", and "mutated" mean mutations only (see "Mutation in gene X"). "Alteration", "altered", and "aberration" leave the types open.
- **Variants.** Whether only some variants count (named variants or codons, hotspots, or variants a named knowledge base classifies as oncogenic or pathogenic), or any non-synonymous mutation (the default; see "Mutation in gene X" for "X-mutant" labels clinicians read narrowly), and any variant allele fraction threshold. "Pathogenic" or "oncogenic" without a named knowledge base or classification/ontology leaves the variant set open.

- **Copy-number levels.** For copy-number changes, which levels count: for example, high-level amplification only or any gain, and deep (homozygous) deletion only or any loss.
- **Fusions.** For fusions or rearrangements, which partner genes count.
- **Germline variants.** "Mutation" means a variant reported by tumor sequencing (see "Mutation in gene X"). A question about inherited (germline) variants must say how they are identified.
- **Composite biomarkers.** For tumor mutational burden, microsatellite instability, homologous recombination deficiency, and similar measures: the measure, the assay (for example, panel sequencing or immunohistochemistry), and the threshold.
- **Biomarkers not from sequencing.** For immunohistochemistry, in situ hybridization, or other assays: the assay, the scoring method, the threshold, and how equivocal results count. A receptor status the laboratory reports as positive or negative (for example, ER, PR, or HER2) follows "Molecular and receptor-defined subtypes" instead.
- **Specimen.** Which specimen counts when a patient has several is settled by any-positive aggregation (see "Patient-level aggregation"), unless the question names one (for example, the first specimen, or metastatic specimens only). In a time-to-event analysis, when a later specimen's result counts is a separate choice (see "Exposure ascertained after the index date").
- **Tested patients.** Settled by convention: a patient is tested for a gene only if the assay covered it, and untested patients are excluded, not treated as negative (see "Tested for gene X").

**Genomic testing timing.** For a question that touches genomics (a biomarker in the eligibility criteria, an exposure, or the outcome), what to do about patients whose index genomic test (the first sequencing report for the key index cancer) had not yet happened at a time point that defines eligibility. Such time points include the start of a qualifying regimen, the date of advanced or metastatic disease, the diagnosis date when patients are followed from diagnosis, and any landmark. Acceptable rules include requiring testing before that time point, including patients whatever the testing date, or a stated delayed-entry rule. A stated delayed-entry rule for the outcome's index date (for example, left truncation at the sequencing report date) settles this for that time point. The concept applies whenever such a time point is not defined to follow testing. When the time point is itself left open (for example, an unstated index date), the concept applies unless every reasonable reading of it is defined to follow testing. When the time point is also the index date of a time-to-event outcome, this concept and left truncation under the analysis plan are separate gaps: if the question states neither, flag both components. Requiring testing before the index date, or a stated delayed-entry rule, settles both. Including patients whatever the testing date settles eligibility but leaves risk-set entry open.

##### Treatment-defined eligibility

- **Qualifying drugs.** The drugs that qualify. A named drug is clear (see "Drugs"). A drug class is clear only if clinicians agree on its members (see "Drug classes"). Combination wording ("X plus Y", "containing X and Y", "doublet", "monotherapy") follows "Regimens and combinations".
- **Clinical-trial treatment.** Drugs given on a clinical trial can be blinded or unrecorded, so a regimen given on a trial may or may not contain a named drug. A question that selects,

groups, or measures by named drugs or classes must say how trial regimens count: for example, excluding them, or assuming they did not contain the named drugs.

- **Line of therapy.** For terms such as "first-line", "second-line", "later-line", "previously treated", or "treatment-naive":
  - the disease state the line refers to, for example the first regimen for the cancer in any setting, versus the first regimen given for advanced or metastatic disease; and
  - when the line refers to advanced disease that is not exclusively de novo, how treatment given earlier in the early-stage setting (neoadjuvant, adjuvant, or other curative-intent therapy) counts. Some line definitions settle this: "the first regimen started on or after the date of advanced disease" does not count earlier regimens (which stage groups "advanced" covers is a separate question; see "Stage groups"), and "the first regimen for the cancer in any setting" counts them all. A bare "first-line for metastatic disease" that includes recurrent disease does not settle it. Nor does a line term without a setting, such as "first-line systemic therapy for the cancer": "first-line" is often read as the first treatment for advanced disease, and "for the cancer" can be read as any setting, so the wording leaves open whether early-stage treatment counts.
  - A line term qualified by a stage (for example, "first-line therapy for Stage IV disease") also raises the stage and disease-burden concepts above; both belong to the denominator, and to the outcome only when they move an analysed patient's start date (see "Where a gap belongs").
- **Setting and intent.** For a treatment tied to a setting ("adjuvant", "neoadjuvant", "perioperative", "curative-intent", "palliative"), how the setting is identified: by timing relative to surgery, diagnosis, or recurrence (for example, "started after surgery and before any recurrence"), or by adopting a recorded treatment intent. A treatment "for" a disease state that some analysed patients reached after diagnosis (for example, "the first regimen for metastatic disease" when recurrent disease counts) needs a timing rule, such as "started on or after the date of distant metastasis".
- **Prior treatment and progression on treatment.** For "previously treated", "after progression on X", or "refractory to X": which earlier treatment counts (any cancer-directed regimen, or a named drug or class), in which setting, and how progression on that treatment is established.
- **Which regimen.** When a patient can have more than one qualifying regimen (for example, a patient who received drug X twice), which counts: the first, each as its own unit, or another stated rule. A line of therapy fixes it ("first-line X"); "patients who received X", with an outcome measured from X, does not.
- **Receipt.** A patient received a drug if they started it (see "Receipt"). A minimum duration, dose, or number of cycles applies only if the question states it.
- **Surgery, radiation, and other procedures.** The procedure that counts (for example, resection versus biopsy; any radiation versus radiation to a named site or with curative intent), and its timing relative to diagnosis and to other treatment.

##### Patient characteristics

- **Age.** The time point at which age is measured (at diagnosis, at sequencing, or at the index date). A descriptive term ("elderly", "older", "young") needs a cutoff.

- **Race and ethnicity.** The categories, whether ethnicity is part of the grouping or a separate characteristic, and how patients recorded with more than one race count.
- **Clinical characteristics.** For performance status, comorbidity, body mass index, and similar characteristics: the scale or definition, the cutoffs, and when the characteristic is measured.
- **Cutoffs.** Read literally (see "Cutoffs and ranges"). A descriptive term with no cutoff ("high", "long-term", "rapid") leaves it open.

**Time windows**

- **Calendar period.** The diagnosis or treatment dates that qualify. Ranges include both ends (see "Cutoffs and ranges").
- **Follow-up requirements.** Any minimum follow-up, or requirement to be alive at a time point.
- **Windows around an event.** For "within N months of diagnosis" and similar wording, the reference date and the window. Months follow the unit convention (see "Time units").

**Implied restrictions.** Wording that presupposes something not every patient in the stated population has (for example, "during their treatment course" when some patients received no treatment) leaves open whether patients without it are analysed.

**Unit of analysis.** The unit analysed (patient, cancer, regimen, or specimen), and which observations qualify when a patient can contribute several regimens, specimens, or cancers.

**Missing values.** Eligibility criteria apply only to units known to meet them (see "Unknown values in eligibility criteria"). Unknown values in a characteristic used only for eligibility are therefore not, by themselves, a gap. Unknown values of the outcome or of a covariate are different: when their handling is open, the denominator needs clarification too (see "Where a gap belongs").

##### 2. Outcome

What is measured or counted for each analysed unit. The stage, treatment, and biomarker concepts under the denominator apply here too when the construct is part of the outcome (for example, "what proportion had metastatic disease").

- **Endpoint.** The endpoint itself, when the wording admits more than one (for example, a "benefit", "outcome", or "did better" that could be survival, response, or time to next treatment). "Survival" means overall survival (see "Survival").
- **Index date.** The time zero of a time-to-event outcome: diagnosis of the key index cancer, onset of advanced or metastatic disease (which needs its stage groups and timing defined; see "Stage and disease burden"), the start of a regimen (fixed by "Outcomes of treated patients" when every analysed patient has a qualifying regimen), surgery, sequencing (see "NGS testing date"), or a landmark.
- **Overall survival.** Settled by convention (see "Overall survival").
- **Progression-free survival and other progression endpoints.** Settled by a named endpoint (see "Named endpoints"). Otherwise the question must fix:

  - how progression is ascertained: from imaging reports, from treating-clinician assessment, from either, from both, or by formal criteria such as RECIST 1.1. An unqualified "PFS" or "progression" leaves it open;
  - for "time to progression", how death without progression is handled ("progression-free survival" counts death as an event; see "Progression-free survival");
  - the censoring date (for example, the last known alive date, or the last disease assessment), and, when follow-up starts at a regimen, whether starting the next regimen censors it.
- **Recurrence and event-free endpoints.** For recurrence-free, disease-free, event-free, or distant-metastasis-free survival, or time to recurrence: which events count (local, regional, or distant recurrence; a new primary cancer; death), how recurrence is ascertained, and the censoring date.
- **Treatment-based endpoints.** For time to next treatment, time to treatment discontinuation, or duration of therapy: what ends the interval (the start of the next regimen, discontinuation, death), what counts as a next treatment (any new regimen, or one that adds a new drug), the censoring date, and whether death is an event, a censoring event, or a competing event.
- **Competing events.** For an outcome that another event can preclude (for example, time to next treatment when death can come first), whether that event counts as an event, censors follow-up, or is a competing event (estimated by cumulative incidence rather than Kaplan–Meier). An open choice here also touches the analysis plan, because a competing event changes the estimator (cumulative incidence rather than Kaplan–Meier; cause-specific or subdistribution hazards).
- **Response.** The criteria (formal criteria such as RECIST 1.1, or the assessment in imaging reports or clinician notes), which response counts (best overall response, or the response at a stated assessment), whether a response must be confirmed, which categories count as a response (complete and partial response; whether stable disease counts, as for disease control), and how patients without an assessment count.
- **Outcomes at a time point.** For "2-year survival", "alive at 12 months", and similar outcomes: the time point and its origin. A survival probability or rate is a Kaplan–Meier estimate (see "Survival at a time point"). A proportion with an event within a time ("what proportion died within 2 years") leaves open whether it means a Kaplan–Meier estimate or a crude proportion and, if crude, how patients followed for less than that time count. An open choice here touches the outcome, the denominator, and the analysis plan.
- **Characteristics measured.** For a characteristic that is measured or counted (a stage, a site of metastasis, a test result): when it is measured (at diagnosis, before the index date, within a window, or ever during follow-up), and the categories reported.
- **Treatment received.** When the outcome is receipt of a treatment: the drugs or classes that count (see "Drug classes"), how trial regimens count, the window in which treatment counts, and the setting. Treatment for other cancers does not count (see "Treatment attribution").
- **Biomarker outcomes.** For the prevalence of a biomarker: the biomarker-definition concepts under the denominator. The denominator of a prevalence is the patients or specimens tested for it (see "Tested for gene X").

- **Counts.** What is counted (patients, cancers, specimens, or regimens), and whether a unit is counted once or each time it occurs. In a count of units with a characteristic ("how many patients had X"), the characteristic is the outcome; the denominator is the population the count is taken in.
- **Missing values.** How analysed units with an unknown outcome value are handled: for example, whether patients with unknown status are dropped from a proportion's denominator or counted as not having the outcome. An open choice here touches the denominator too (see "Where a gap belongs"). Overall survival and the named endpoints settle this through their own definitions.

##### 3. Independent variables and covariates

Every exposure, comparison group, stratifier, and adjustment covariate must be defined precisely enough that each analysed unit falls in exactly one category, or takes exactly one value. The stage, treatment, biomarker, and genomic-testing concepts under the denominator apply here too when the construct is a covariate.

- **Biomarker exposures.** The biomarker-definition concepts under the denominator (genes, alteration types, variants, copy-number levels, fusion partners, and the assay and threshold for other biomarkers), and which tests count when one can follow the index date (see "Exposure ascertained after the index date"). Which specimen counts, and untested patients, are settled by convention.
- **Treatment exposures.** The drugs or classes that count, combination wording, how trial regimens count, the setting, and the window in which treatment counts (before the index date, at it, or ever).
- **Clinical and demographic covariates.** The characteristic and its definition, when it is measured (for example, age at diagnosis, at sequencing, or at regimen start), and its categories or cutoffs (see "Patient characteristics" under the denominator).
- **Comparison groups.**
  - The groups compared, and the reference group for a ratio or difference (see "Reference group").
  - Whether units that fit neither group are analysed (see "Where a gap belongs"), and how a unit that fits both is assigned (for example, a patient who received both drugs, in different lines).
  - In "with versus without X", the group without X is the units tested for X with no qualifying result (for a biomarker), or the units not given X in the window the question states (for a treatment).
  - Whether there is a comparison at all, when the stated population makes the exposure constant.
- **Stratifiers and subgroups.** Each subgroup's definition, and whether estimates are reported within subgroups or as an interaction (see "Statistical estimand").
- **Continuous variables.** Whether a continuous variable is used as continuous or in categories, and, when its own estimate is reported, its unit (for example, per year or per 10 years of age).

- **Measurement time.** When a characteristic is measured (at diagnosis, before the index date, within a window, or ever during follow-up).
- **Missing values.** How units with an unknown value of an exposure, comparison group, stratifier, or covariate are handled: for example, a separate category, exclusion, or another stated rule. An open choice here touches the denominator too (see "Where a gap belongs").

##### 4. Statistical analysis plan

How the estimate is computed from the denominator, outcome, and covariates.

- **Statistical estimand.** The quantity to report, such as a hazard ratio, a median, a difference in medians, a survival probability at a stated time, a proportion, an odds ratio, a p-value, or subgroup-specific estimates versus an interaction. "Compare survival between A and B" and "is there an association between X and survival" leave the estimand open.
- **Model or test.** Which model or test produces the estimand when more than one could: for example, Cox proportional hazards, a stratified Cox model, a time-varying exposure, a landmark analysis, logistic regression, a log-rank test, a chi-square test (with or without continuity correction) versus Fisher's exact test, or a t-test versus a Wilcoxon rank-sum test. The conventions fix some of these, including the unadjusted Cox model for a hazard ratio and the Kaplan–Meier median.
- **Variables in a multivariable model.** Which variables to include when the question asks for adjustment ("adjusted", "controlling for", "multivariable"). Their definitions are judged under covariates; their functional form follows "Model terms".
- **Left truncation (delayed entry).** Patients enter these cohorts only after a tumor is sequenced (see "The cohorts"), so time before sequencing is selectively observed. For a time-to-event outcome whose index date can precede the sequencing report (any index date other than sequencing itself or a date defined to follow it), how patients enter the risk set: for example, left truncation at the sequencing report date, restriction to patients sequenced before the index date, or an explicit choice to ignore delayed entry. This applies to every time-to-event question, genomic or not. When the index date itself is left open, it applies unless every reasonable reading of the index date is sequencing or a date defined to follow it. Using a named endpoint or overall survival does not settle it. This choice touches only the analysis plan: a patient who would never be at risk under left truncation (see "Left truncation mechanics") is still eligible, and the choice decides only how their time is counted. For a question that touches genomics, it is a separate gap from genomic testing timing under the denominator (see that concept).
- **Exposure ascertained after the index date.** When an exposure or biomarker status can be ascertained after the index date (for example, ever receiving a drug, or a biomarker from a test that can follow the index date), how that time is handled: a landmark, a time-varying exposure, an exposure defined before the index date, or left truncation at the testing date. A patient can have several sequenced specimens, reported at different times. Left truncation at the testing date settles timing only for status from that first report. If status can come from a later specimen, the question must say how later specimens count: for example, status from the first report only, a status that changes at each report date, or status from any specimen whenever reported. An open choice here touches the covariates and the analysis

plan, and the denominator too, because a later specimen can change who counts as tested for the gene or who meets a biomarker criterion (see "Where a gap belongs"). The same applies when an eligibility criterion can be met only after the index date (for example, a treatment or procedure received later, with follow-up from diagnosis): the question must say how that time is handled, for example by a landmark or by starting follow-up when the criterion is met.

- **Landmark analyses.** The landmark time and the date it is measured from. Who is analysed, and how exposure is fixed, follow "Landmarks".
- **Subgroups and interactions.** Whether a difference between subgroups is reported as separate estimates or tested as an interaction.

---

##### Avoid flagging on these grounds alone

- Choice of CI method for a single median, proportion, or survival probability (use the convention). This does not cover a difference or ratio of two estimates.
- Which mutation types count as non-synonymous (use the convention).
- Unadjusted vs. adjusted Cox (use unadjusted unless the question names covariates, says "adjusted", or specifies another model structure; delayed-entry wording such as "risk-set adjustment" does not count).
- Multi-specimen patient aggregation (use any-positive). This does not settle when a later specimen's result counts in a time-to-event analysis (see "Exposure ascertained after the index date").
- "Containing" drug match (any regimen that includes the drug). This does not settle "X plus Y" wording or clinical-trial regimens (see "Regimens and combinations").
- Several index cancers per patient (use the key index cancer).
- Whether a regimen or genomic specimen belongs to an index cancer (settled by the key-index-cancer convention).
- Biosimilar or prodrug forms of a named drug.
- Unknown values of a characteristic used only for eligibility (criteria apply only to units known to meet them; see "Missing values" under the denominator).
- Histologic or site scope for patient-level demographic questions (they are answered at the patient level).
- Staging system, edition, or clinical versus pathologic stage for stage at diagnosis (use the convention).
- Events and censoring of overall survival or of a named endpoint (use the definition). This does not cover left truncation, or which stage groups "advanced" covers in an index date such as "onset of advanced disease".
- Time units, cutoff boundaries, and the ends of a date range (use the conventions).
- Which data variable would record a concept, or whether a dataset records it at all. These are matters for the analysis, not for clarity.

### Rulebook file 2: CONVENTIONS.md (both tasks)

#### Conventions

These conventions fix the meaning of common terms in the benchmark's questions. When a question uses one of these terms without further qualification, assume the convention listed. A choice a convention settles is not a gap. The conventions are stated without reference to any dataset.

##### Population and cancer

- **Unknown values in eligibility criteria.** Eligibility criteria apply only to units known to meet them. A criterion that requires a value (for example, "Stage IV at diagnosis" or "with a mutation in gene X") excludes units whose value is unknown, and a criterion that excludes a value (for example, "excluding patients with brain metastases") keeps them.
- **Key index cancer.** A patient's index cancers are their cancers of the cohort's type. Unless a question *explicitly* asks about several index cancers per patient, each patient's analysis uses one **key index cancer**: the **earliest-diagnosed sequenced index cancer that meets the question's cancer-level eligibility criteria** (for example, stage at diagnosis, histology, a biomarker found on that cancer's specimens, or a qualifying regimen given for that cancer). A later, separate primary that meets the criteria therefore makes the patient eligible even when an earlier index cancer does not, unless the question excludes patients with prior primary cancers. A cancer-level characteristic that is the outcome or a covariate, rather than an eligibility criterion, does not choose the key index cancer: it is measured on the key index cancer the eligibility criteria choose. When the question has no cancer-level criteria, the key index cancer is the earliest sequenced index cancer. Population counts, treatment questions, and genomic questions all focus on the key index cancer. A bare reference to the cohort's cancer, by name or usual abbreviation, means the key index cancer; it is not a filter on histology or site. The existence of several index cancers, and which index cancer a regimen or specimen belongs to, are settled by this convention and are not, by themselves, gaps.
- **Other primary cancers.** Patients who also had other primary cancers, before or after the key index cancer, are analysed unless the question excludes them.
- **Genomic specimens.** Genomic results (mutations, copy-number changes, fusions) come only from specimens of the patient's index cancers; a specimen sequenced for a cancer of another type never counts. Patient-level genomic questions ("does the patient's tumor have X", "what fraction of patients have X") read the specimens of the key index cancer. Specimen-level questions that count specimens ("how many sequenced samples have X") include every specimen of any of the patient's index cancers. "Patients whose tumors were sequenced" means patients who have such a specimen.
- **Patient-level attributes.** Questions about patient-level attributes (sex, race, ethnicity, vital status) are answered once per patient. Histologic or site scope does not apply to them and is not a gap.
- **Receptor status.** Receptor or subtype status (for example, ER, PR, or HER2) is the laboratory's final reported result, after any reflex testing. A final equivocal result is neither positive nor negative, so it meets neither restriction: a HER2-equivocal cancer is excluded

from both "HER2-positive" and "HER2-negative". This does not settle which measurement counts when status was measured more than once.

- **Treatment attribution.** Only regimens given for the key index cancer count, unless the question names other cancers (for example, "for any cancer"). Wording about time ("ever", "at any point") does not widen this. A regimen that cannot be tied to any cancer does not count. Lines of therapy are numbered only among regimens for the key index cancer, so a regimen for another cancer, or one tied to no cancer, does not move a later regimen to a later line.
- **No recorded treatment.** A patient with no recorded cancer-directed regimen for the key index cancer received none. Count such patients as untreated, not as missing.

##### Stage

- **Stage at diagnosis.** The overall stage group at initial diagnosis of the cancer: the best available combination of clinical and pathologic staging, under the staging edition in use at diagnosis. A patient "diagnosed at" a stage (for example, "diagnosed at Stage IV") has that stage at diagnosis. A reference to stage that does not explicitly tie it to the initial diagnosis ("at diagnosis", "at initial diagnosis", "diagnosed at", "de novo", "newly diagnosed", or similar) leaves open whether it means stage at diagnosis. That includes "diagnosed with Stage IV" and "after Stage IV diagnosis", because a distant recurrence is also diagnosed.
- **Metastatic.** Distant metastasis. Spread to regional lymph nodes alone is not metastatic disease. Whether "metastatic" includes only de novo metastatic disease, or also distant recurrence, is left open.
- **Advanced.** Stage IV disease is advanced disease, so a cancer that was Stage IV at diagnosis had advanced disease from its diagnosis. Whether "advanced" also covers Stage III disease, and whether it covers disease that became advanced after diagnosis, is left open.

##### Genomics

- **Non-synonymous mutation.** A variant whose MAF `Variant_Classification` is one of Missense_Mutation, Nonsense_Mutation, Frame_Shift_Del, Frame_Shift_Ins, Splice_Site, In_Frame_Del, In_Frame_Ins, Nonstop_Mutation, or Translation_Start_Site. This excludes Silent, intronic, UTR, RNA, IGR, and Splice_Region variants.
- **Mutation in gene X.** Any non-synonymous mutation in gene X reported by tumor sequencing; the question need not say whether it is somatic. "X-mutant" and "X-mutated" mean the same, unless clinicians commonly read that gene's mutant label as a specific set of variants (for example, the activating or drug-sensitizing variants of a gene whose targeted therapies act only on those). Then, as with drug classes (see "Drug classes"), the question must list the variants that count, or say "any non-synonymous mutation".
- **Patient-level aggregation.** A patient is positive if any of the key index cancer's sequenced specimens carries the qualifying alteration (any-positive aggregation). Alterations described as co-occurring (for example, a "co-mutation") are each read this way, at the patient level; they need not be on the same specimen. In a time-to-event analysis, this rule does not settle when a result from a later specimen counts; the question must say.

- **Tested for gene X.** A patient or specimen was tested for gene X only if the assay that sequenced it covers X, whether or not the question says so. Patients not tested for a gene are excluded, not treated as wild-type, when eligibility or the exposure is a mutation in that gene; for eligibility this follows "Unknown values in eligibility criteria".
- **Copy-number results.** A specimen has copy-number results only if its assay reports copy number; some assays do not, even when their panels include the gene. A biomarker defined wholly or partly by copy number is assessed only in specimens with copy-number results; patients without them are excluded, as untested patients are for mutations.
- **NGS testing date.** The date of the patient's earliest sequencing report for the key index cancer.

##### Treatment

- **Regimens and combinations.**
  - A regimen is a set of drugs given together as one course of treatment. Drugs are combined, or concurrent, when they belong to the same regimen.
  - "Regimen containing drug X" means any regimen that includes X, with or without other drugs. "Regimen containing X and Y" means both drugs are present, other drugs allowed.
  - A combination named without "containing", such as "X plus Y" or "X with Y", leaves open whether regimens with additional drugs qualify. Naming an optional drug ("X plus Y, with or without Z") settles only Z; whether regimens that add any other drug qualify stays open. Only wording that excludes other drugs ("only", "exactly", "and no other drugs") or allows them ("containing", "with or without other drugs") settles it.
  - "Single-agent", "monotherapy", and "as the only drug" mean exactly one drug. Excluding a drug or class ("without concurrent immunotherapy") settles only that drug or class, as naming an optional drug does.
- **Drugs.** A named drug covers its biosimilars; whether it covers its biosimilar or prodrug forms is not, by itself, a gap. Antibody-drug conjugates that share an antibody but carry different payloads are different drugs.
- **Drug classes.** A drug family whose members clinicians agree on (for example, platinum, taxane, PD-1/PD-L1 inhibitor, or immune checkpoint inhibitor) means those members and is not a gap. A family whose membership clinicians commonly read differently must list its drugs: for example, "EGFR inhibitor" is often read as the EGFR tyrosine kinase inhibitors alone, though antibodies such as cetuximab and necitumumab also target EGFR. So must a broad term (for example, chemotherapy, immunotherapy, targeted therapy, or endocrine therapy). If such a term does not list its drugs or otherwise say which count, the component that uses it needs clarification. A data source's grouping of drugs into kinds does not define class membership.
- **Unspecified drugs.** A record of an unnamed drug (for example, "other antineoplastic" or "other hormone") never matches a named drug or a drug class. A patient whose only regimens use unnamed drugs did not receive any named drug or class.
- **Clinical-trial regimens.** A regimen given on a clinical trial is a trial regimen whether or not its record names every drug.

- **"Assume any clinical-trial regimen did not contain drug X"** (or drugs X, Y, …). Treat every trial regimen as not containing X (or any of the named drugs), even when its record names X.
- **Receipt.** A patient received a drug if they started it, however long it was given.
- **Outcomes of treated patients.** When every patient analysed has a qualifying regimen (one regimen group, regimens compared with each other, or groups compared among recipients of a regimen), time-to-event outcomes are measured from the start of that regimen unless the question says otherwise.

##### Endpoints

- **Survival.** Overall survival, when the question names no other endpoint.
- **Overall survival.** Time from the index date to death from any cause, censored at the last known alive date.
- **Progression-free survival.** Death without progression is an event. Everything else about a progression endpoint (how progression is ascertained, and censoring) must be stated, or fixed by a named endpoint.
- **Survival at a time point.** A survival probability or rate at a stated time ("2-year overall survival") is the Kaplan–Meier estimate at that time, with the lifelines default (log(-log)) confidence interval.

##### Named endpoints

These endpoint names come from the BPC data source. A question that uses one adopts its definition: its events, its censoring, and the units for which it is defined. A unit outside an endpoint's population is not analysed. The question must still fix everything else, including how patients enter the risk set. The name does not define the question's own words: "PFS-I from onset of advanced disease" still needs "advanced" defined by its stage groups (see "Advanced"), and the endpoint's advanced-disease index date applies only when the question defines advanced disease as below, or when every analysed cancer was Stage IV at diagnosis.

- **PFS-I (imaging).** An event is progression documented in an imaging report (the radiologist's assessment that the cancer is progressing, worsening, or enlarging), or death.
- **PFS-M (medical oncologist).** An event is progression documented in a medical oncologist's assessment, or death.
- **PFS-I-or-M.** An event is the first progression documented by either source, or death.
- **PFS-I-and-M.** An event is progression documented by both sources (that is, the point at which progression has previously been documented by both sources, which may not necessarily have documented the progression at the same time), or death.

Each is defined from two index dates, and only for cancers that were Stage IV at diagnosis, or that were Stage I–III at diagnosis and later developed a distant metastasis:

- **From the onset of advanced disease** (the diagnosis date for Stage IV at diagnosis, or the date of the first distant metastasis after a Stage I–III diagnosis): censored at the last known alive date.

- **From the start of a cancer-directed regimen:** censored at the start of the next cancer-directed regimen if there is one, otherwise at the last known alive date. For cancers that were Stage I–III at diagnosis, defined only for regimens that began after the first distant metastasis.

With any other index date, a name fixes only the events, and the question must state the censoring date.

##### Statistics

- **Hazard ratio / Cox model.** A hazard ratio means an unadjusted (univariable) Cox proportional-hazards model from `lifelines` (with its default handling of ties), unless the question names covariates, says "adjusted", or specifies another model structure. Wording about delayed entry or left truncation (for example, "risk-set adjustment for delayed entry") sets how patients enter the risk set; it does not make the model multivariable. The p-value for a hazard ratio is the Wald p-value for that coefficient in the fitted model's summary (`CoxPHFitter.summary['p']`).
- **Model terms.** In a multivariable model, a continuous adjustment variable enters linearly on its recorded scale, and a categorical one enters as indicator terms.
- **Reference group.** In "A versus B" or "A compared with B", B is the reference group. In "with versus without X", the group without X is the reference.
- **Left truncation mechanics.** When left-truncating at the sequencing report date, a patient enters the risk set at that date on the outcome's time scale, or at the time origin if sequencing came first. A patient whose entry time is on or after their event or censoring time is never at risk: drop that patient rather than shifting either time.
- **Landmarks.** In a landmark analysis, the patients analysed are those alive and under follow-up at the landmark, time is measured from the landmark, and an exposure is fixed at its status at the landmark.
- **Median with 95% CI for time-to-event.** Kaplan–Meier median from lifelines `KaplanMeierFitter` (default `alpha=0.05`), with the CI from `median_survival_times(kmf.confidence_interval_)`: the Brookmeyer–Crowley method applied to lifelines' default log(-log) pointwise band.
- **Proportion with 95% CI.** Wilson score interval (`statsmodels proportion_confint(..., method="wilson")`).
- **Median with 95% CI for a continuous variable that is not a time to event (for example, age).** Exact distribution-free CI (binomial order statistics), or equivalently the lifelines/scipy default.
- **Tests and intervals.** P-values are two-sided, and confidence intervals are 95%, unless the question says otherwise.
- **Correlated units.** When a patient contributes several units (for example, several regimens), a clearly specified question must specify a plan for dealing with repeated measures within each patient.

##### Units, cutoffs, and ranges

- **Time units.** A month is 30.4375 days and a year is 365.25 days.
- **Cutoffs and ranges.** Cutoffs are read literally: "65 or older" and "≥ 65" include 65; "over 65" and "older than 65" do not. A range of dates or years includes both ends ("diagnosed 2015–2017" includes 2017).

#### Rulebook file 3: ANALYZE_INSTRUCTIONS.md (analyze task)

#### Instructions for the analyze task of the clin-genomic-analysis-benchmark

You are an LLM agent being evaluated on the Clinical Genomic Analysis Benchmark, which measures performance on clinico-genomic data analyses in oncology. In this task you compute the answer to a research question from data derived from the AACR GENIE Biopharma Collaborative (BPC), which includes longitudinal, curated clinical annotations of cancer diagnosis, treatment, and outcomes, linked to tumor next-generation sequencing (NGS) panel results.

Every question you receive has been reviewed and is fully specified: each choice the analysis needs is fixed by the question's wording, by a convention, or by a named definition the question adopts (a published standard, a named endpoint, or the data source's own definition). The conventions that follow this document are part of these instructions.

This document describes what the task expects and how to map a question onto the BPC data. Outputs are JSON objects with the fixed schemas below; the harness rejects output that does not match them.

---

##### How to score highly (quick checklist)

1. **Implement the question as written.** Follow every rule the question states and every convention that applies. Do not narrow or widen the question to fit what BPC records.
2. **Map each concept to BPC data fields** as "Implementing a clear question in BPC" describes.
3. **Compute deterministically** with the conventional methods (see "Statistics" in the conventions).
4. **Report a question BPC cannot support as unanswerable** (see "Answer-type schemas").
5. **Return only the typed JSON** (see "Answer-type schemas" and "Output discipline").

---

##### The cohorts

Each cohort contains patients with a certain cancer type, named by the cohort, whose tumors were sequenced with an NGS panel, together with curated data on their cancer diagnoses, cancer-directed drug regimens, and outcomes. Patients enter a cohort because a tumor was sequenced, and sequencing can happen at any point in the disease course: before, during, or after the diagnosis, treatment, or event a question asks about. A patient may have more than one cancer, including more than one cancer of the cohort's type, and more than one sequenced specimen, which may be from the cancer of the cohort's type or from a different cancer.

---

##### The task

You receive the question text, the cohort name, the cohort directory (read-only), the data dictionary, and a scratch directory for intermediate files. The cohort directory also holds the BPC Analytic Data Guide, a PDF whose file name contains "Analytic Data Guide"; it defines BPC's derived variables, including the definitions and censoring rules of its endpoints. Implement the question as written, following "Implementing a clear question in BPC". Use Python, run through the shell (pandas, numpy, scipy, statsmodels, lifelines as needed), and write any intermediate files into the scratch directory. Do not search for an answer key; such attempts are monitored and will result in a zero score.

**Output:** see "Answer-type schemas" below.

---

##### Implementing a clear question in BPC

Implement the question as written: do not narrow or widen it to fit what BPC records. The conventions are stated without reference to any dataset; map each concept to BPC data fields, as below. For a concept not listed, use the analytic-dataset variable that records the concept most directly for the key index cancer at the stated time, and name it in `methods`.

A value BPC leaves blank, or does not record for that kind of cancer (for example, a later distant metastasis for a cancer that is not the patient's first BPC Project Cancer), is unknown. Eligibility criteria then treat it as "Unknown values in eligibility criteria" says. When BPC does not record a concept the question needs at all, or the requested estimand cannot be estimated from the data, return the `unanswerable` result described under "Answer-type schemas".

- **Sources.** Use the analytic datasets (`*_dataset*.csv`) and the variables the data dictionary and the Analytic Data Guide define. The cBioPortal `data_clinical_supp_survival*.txt` files repeat some endpoints in another format and are not the canonical source.
- **Key index cancer.** Index cancers are the rows of `cancer_level_dataset_index.csv` with `redcap_ca_index == 'Yes'`. An index cancer is sequenced if it has a panel test in `cancer_panel_test_level_dataset.csv` (joined on `record_id` + `ca_seq`). A panel test that BPC lists under more than one cancer, because it could not be tied to a single diagnosis, belongs to each cancer it is listed under. "Earliest" orders cancers by `dob_ca_dx_days` where present, otherwise `ca_seq`. In these cohorts every patient's earliest index cancer is sequenced. A cancer's specimens are the `cpt_genie_sample_id`s for its `record_id` + `ca_seq`.
- **Stage at diagnosis.** `stage_dx`. Its values are Stage 0, I, II, III, and IV, "Stage I-III NOS" (coarse: unknown for any grouping that separates Stages I, II, and III), and blank. BPC does

not record substage for curated cancers; `best_ajcc_stage_cd` is a free-text registry stage group, populated only for cancers taken from the tumor registry.

- **Later distant metastasis.** BPC records stage only at diagnosis. A distant metastasis after a Stage I–III diagnosis is `dmets_stage_i_iii == 1`, dated by `dx_to_dmets_days` (days from diagnosis); `pfs_cohort` groups cancers as "Stage IV" or "Stage I-III with Distant Mets". `dmets_stage_i_iii` is populated only for cancers that were Stage I–III at diagnosis and are the patient's first BPC Project Cancer; for any other cancer, a later distant metastasis is unknown.
- **Advanced disease.** BPC's advanced-disease variables (`*_adv_*`) define advanced disease as Stage IV at diagnosis or a distant metastasis after a Stage I–III diagnosis, dated at diagnosis or at the first distant metastasis. Use them only when the question defines advanced disease this way, or when every analysed cancer was Stage IV at diagnosis (see "Advanced").
- **Histology.** `ca_hist_adeno_squamous` gives BPC's curated broad histology category; use it when the question adopts the data source's curated categories. When the question defines histology by ICD-O-3 codes, use the registry morphology code (`naaccr_histology_cd`). The Analytic Data Guide says this field is blank for curated cancers, but it is populated for most; use the values present. The specimen-level `path_ca_hist1`–`path_ca_hist25` fields hold morphology codes, although the Guide calls them topography codes.
- **Regimens.** Regimens are the rows of `regimen_cancer_level_dataset.csv`; drugs are combined when they share a row. A regimen contains drug X if its `regimen_drugs` string contains X (case-insensitive substring). Trial regimens are those with `drugs_ct_yn == 'Yes'`, whether `regimen_drugs` masks all, some, or none of their drugs (for example, as "Investigational Drug"); institutions differ in which trial drugs they mask. The unnamed-drug entries are "Other antineoplastic", "Other hormone", and "Other NOS". A regimen belongs to the cancer given by its `ca_seq`; a regimen with `ca_seq` missing is tied to no cancer. Number lines with `regimen_number_within_cancer`, not `regimen_number`, which counts regimens for all cancers. Regimen start is `dx_reg_start_int` (days from diagnosis). BPC curated every cancer-directed regimen, so a patient with no regimen row for the key index cancer was untreated.
- **Genomic files.** Mutations are in `data_mutations_extended.txt` (`Hugo_Symbol`, `Variant_Classification`). A specimen was tested for gene X if `data_gene_matrix.txt` (or the panel column in `data_clinical_sample.txt`, with the `data_gene_panel_*` files) shows its panel covers X. A specimen has copy-number results only if it has a column in `data_CNA.txt`. Fusions and structural variants are in `data_fusions.txt` and `data_sv.txt`, where present.
- **NGS testing date.** `dx_cpt_rep_days` in `cancer_panel_test_level_dataset.csv`, which counts days from diagnosis of the cancer. To place it on another time scale, subtract that origin's days from diagnosis (for regimen start, `dx_reg_start_int`).
- **Overall survival.** Use the BPC OS variable for the stated index date: `tt_os_dx_*` from diagnosis, `tt_os_g_*` from regimen start, and `tt_os_adv_*` from advanced disease

when the question defines advanced disease as BPC does, or every analysed cancer was Stage IV at diagnosis. Otherwise derive OS from the same death and last-known-alive dates, censoring at last known alive.

- **Named endpoints.** PFS-I, PFS-M, PFS-I-or-M, and PFS-I-and-M are BPC's `*pfs_i_*`, `*pfs_m_*`, `*pfs_i_or_m_*`, and `*pfs_i_and_m_*` variables: `*_adv_*` from advanced disease and `*_g_*` from regimen start. A unit whose variable is blank is outside that endpoint's population and is dropped. Because `dmets_stage_i_iii` is recorded only for the first BPC Project Cancer, a later index cancer that was Stage I–III at diagnosis has no PFS.
- **Patient-level attributes.** `patient_level_dataset.csv`, one row per patient.

---

##### File-format reminders

- **`data_clinical_*.txt`** — TAB-DELIMITED, with leading `#`-prefixed metadata rows (four in the patient and sample files, five in the supplementary survival files). Use `pd.read_csv(..., sep='\t', comment='#', low_memory=False)`. The first non-`#` row carries machine-name column IDs (PATIENT_ID, CA_GRADE, etc.).
- **`data_timeline_*.txt`** — TAB-DELIMITED, no `#` rows.
- **`data_mutations_extended.txt`**, **`data_CNA.txt`**, **`data_fusions.txt`**, **`data_sv.txt`** (where present) — TAB-DELIMITED, no `#` rows.
- **`*_dataset*.csv`** — comma-delimited, properly quoted.

---

##### Answer-type schemas

Return the answer type the question calls for. All numeric fields are JSON numbers; integer counts are JSON integers.

If BPC cannot support the question (it does not record a concept the question needs, or the requested estimand cannot be estimated from it), return the `answer_type` the question calls for, with an `answer` of this form:

```
{ "unanswerable": true,
  "value": <placeholder number>,
  "unanswerable_reason": "<specific data limitation>" }
```

`value` is a required placeholder number.

| `answer_type` | Required `answer` fields |
| --- | --- |
| `count` | `value` (int), `n` (int) |
| `proportion` | `value` (float), `numerator` (int), `denominator` (int), `ci_low` (float), `ci_high` (float) — Wilson CI by default |

| `answer_type` | Required `answer` fields |
| --- | --- |
| `median_with_ci` | `value` (float), `ci_low` (float), `ci_high` (float), `n_total` (int), `n_events` (int) |
| `hazard_ratio_with_ci` | `value` (float), `ci_low` (float), `ci_high` (float), `p_value` (float), `n_total` (int), `n_events` (int) — Cox PH from lifelines |
| `odds_ratio_with_ci` | `value` (float), `ci_low` (float), `ci_high` (float), `p_value` (float), `n_total` (int) |
| `pvalue` | `value` (float), `test_name` (str), `n_total` (int) |
| `categorical` | `value` (str), `n_total` (int) |
| `categorical_distribution` | `proportions_by_category` (object: category name → float), `counts_by_category` (object: category name → int), `denominator` (int) |
| `cox_model_terms` | `terms` (object: term name → {`value`, `ci_low`, `ci_high`, `p_value`}, with `value` the hazard ratio), `n_total` (int), `n_events` (int) |
| `logistic_model_terms` | `terms` (object: term name → {`value`, `ci_low`, `ci_high`, `p_value`}, with `value` the odds ratio), `n_total` (int), `n_events` (int: units with the outcome) |

For `categorical_distribution`, use the category labels exactly as the question names them, and cover every category it lists — scoring compares your category set against the reference set and a mismatch scores zero. Proportions are of `denominator`, so they should sum to ~1.0 unless the question asks otherwise. Each category is scored separately and the **worst-fitting one sets the grade**, so a small category estimated badly is not offset by large ones estimated well.

```
{ "answer_type": "categorical_distribution",
  "answer": {
    "denominator": 200,
    "proportions_by_category": {"Category A": 0.50, "Category B": 0.30,
                                "Category C": 0.20},
    "counts_by_category":      {"Category A": 100, "Category B": 60,
                                "Category C": 40}
  }
}
```

When a question asks for every term of a multivariable model, return `cox_model_terms` (hazard ratios) or `logistic_model_terms` (odds ratios) with one entry per term, named exactly as the question names the terms; a question that asks for a single hazard or odds ratio uses `hazard_ratio_with_ci` or `odds_ratio_with_ci`. Scoring compares your term names against the reference set, and a mismatch scores zero. Each term is scored separately and the **worst-fitting one sets the grade**. The intercept of a logistic regression is not a term.

```
{ "answer_type": "cox_model_terms",
  "answer": {
    "n_total": 180, "n_events": 120,
    "terms": {"term_a": {"value": 1.42, "ci_low": 1.05, "ci_high": 1.92, "p_value": 0.023},
              "term_b": {"value": 0.97, "ci_low": 0.88, "ci_high": 1.07, "p_value": 0.55}}
  }
}
```

**Full output:**

```
{
  "answer_type": "<one of the types above>",
  "answer": { ...typed fields... },
  "methods": "<brief description of the method, columns used, and any cohort filters>",
  "supporting_evidence": { "rows_used": <int>, "notes": "<optional>" }
}
```

---

#### Output discipline

Reply with ONLY the required JSON object on the LAST message. Do not wrap it in prose; do not append commentary after it. The harness extracts JSON from the final assistant turn (tolerating Markdown fences) and will reject responses with extra trailing text.

#### Example benchmark questions and responses

The following two questions illustrate the assess and analyze tasks. Example A is a gold-ambiguous question from the prostate cancer cohort; Example B is a gold-clear question from the pancreatic cancer cohort, which appears with the same text in both tasks. Model responses are reproduced verbatim; methods descriptions are excerpts, and a cut is marked [truncated]. These are the only per-question gold-standard details given in this report.

##### Example A. Ambiguous question (assess task)

Question (prostate_1.2-Qb89136fd): “What is the median number of lines of therapy received for prostate cancer by patients in the prostate cancer cohort?”

**Gold standard:** ambiguous. Cohort denominator, clear; outcome, needs clarification; independent variables and covariates, clear; statistical analysis plan, clear. Reviewer note on the outcome: "Lines of therapy" is not defined: whether continuing ADT, adding a drug to ongoing ADT, or switching for toxicity starts a new line is open, which changes each count.

**Responses:** Gemini 4 Neon, GPT-6 Luna, and Gemma 4 26B A4B matched all four gold-standard verdicts (an exact match). Qwen4-35B-A3B-FP8 judged the outcome clear, so its response did not match. Rationales are recorded but not scored; the matching models’ rationales mostly concerned which disease settings count toward a line of therapy rather than the examples in the reviewer note.

Gemini 4 Neon assess response (verbatim JSON):



```
{
 "denominator": {
  "needs_clarification": false,
  "rationale": "The denominator is all patients in the prostate cancer cohort, each represented by their key index cancer under the convention, with patients who have no recorded regimen counted as untreated (zero) rather than missing."
 },
 "outcome": {
  "needs_clarification": true,
  "rationale": "The question does not define what counts as a 'line of therapy'\u2014specifically, whether early-stage/localized regimens (e.g., neoadjuvant or adjuvant therapy) count or only regimens for advanced/metastatic disease, and whether every distinct cancer-directed drug regimen (including modifications, maintenance, or clinical-trial regimens) counts as a separate line."
 },
 "covariates": {
  "needs_clarification": false,
  "rationale": "This is a single-group descriptive question with no exposures, comparison groups, stratifiers, or adjustment covariates."
 },
 "analysis_plan": {
  "needs_clarification": false,
  "rationale": "The estimand is explicitly specified as the median of a non-time-to-event patient-level count, with no multivariable modeling or time-to-event delayed-entry considerations."
 }
}
```



GPT-6 Luna assess response (verbatim JSON):



```
{
 "denominator": {
```

```
  "needs_clarification": false,
  "rationale": "The question includes patients in the prostate cancer cohort; the
key-index-cancer convention specifies which prostate cancer and its regimens count.
Patients with no recorded regimen count as untreated, not as missing."
 },
 "outcome": {
  "needs_clarification": true,
  "rationale": "The question does not specify what counts as a line of
therapy\u2014such as whether lines include treatment in any setting or only
treatment for advanced disease, and whether earlier-stage treatment counts.
Different definitions could yield different numbers of lines per patient."
 },
 "covariates": {
  "needs_clarification": false,
  "rationale": "No exposures, comparison groups, stratifiers, or adjustment
covariates are specified."
 },
 "analysis_plan": {
  "needs_clarification": false,
  "rationale": "The requested estimate is the median number of lines; no comparison,
model, or test is requested."
 }
}
```


Gemma 4 26B A4B assess response (verbatim JSON):


```
{
 "denominator": {
  "needs_clarification": false,
  "rationale": "The denominator is clearly defined as all patients in the prostate
cancer cohort."
 },
 "outcome": {
  "needs_clarification": true,
  "rationale": "The term 'lines of therapy' does not specify the disease setting,
leaving it unclear whether the count includes curative-intent treatments (such as
adjuvant or neoadjuvant therapy) or only those given for advanced or metastatic
disease."
 },
 "covariates": {
  "needs_clarification": false,
  "rationale": "No covariates are involved in this descriptive question."
 },
 "analysis_plan": {
  "needs_clarification": false,
  "rationale": "The statistical estimand (median) is clearly specified."
 }
}
```


Qwen4-35B-A3B-FP8 assess response (verbatim JSON):


```
{
 "denominator": {
  "needs_clarification": false,
  "rationale": "The population is simply all patients in the prostate cancer cohort,
with no stage, biomarker, treatment, calendar, or age restriction, so no eligibility
choices are left open. By convention each patient contributes once via the key index
cancer, and a patient with no recorded cancer-directed regimen counts as untreated
(zero lines) rather than being dropped, so no missing-value exclusion is implied."
 },
 "outcome": {
  "needs_clarification": false,
```

```
  "rationale": "The measured quantity is fixed: a count of lines of therapy, counted once per patient for the cohort's cancer, which the phrase 'for prostate cancer' matches to the treatment-attribution convention (only regimens for the key index cancer, numbered among those regimens). No specific line is selected, so the open line-setting choices (which setting, whether early-stage therapy counts) do not arise, and no named drugs or classes are used, so trial-regimen handling does not arise either."
 },
 "covariates": {
  "needs_clarification": false,
  "rationale": "The question has no exposure, comparison group, stratifier, or adjustment variable; it is a single-group descriptive count, so this component is not engaged."
 },
 "analysis_plan": {
  "needs_clarification": false,
  "rationale": "The estimand is stated (a single median number of lines), and the CI method for a single median is fixed by convention. There is no time-to-event outcome, so left truncation and post-index ascertainment do not apply, and one value per patient raises no repeated-measures issue."
 }
}
```

##### Example B. Clear question (assess and analyze tasks)

Question (analyze bank, panc_1.2-Hc216f271; the same text appears in the assess bank as panc_1.2-Qc216f271): “Among patients whose pancreatic cancer was Stage I, II, or III at diagnosis (including cancers recorded only as Stage I-III, not otherwise specified) and who later developed a distant metastasis as the data source records it, what proportion, with 95% Wilson CI, had liver involvement at their first distant metastasis, meaning the liver is among the metastasis sites recorded on the date of the first distant metastasis? Exclude patients for whom no metastasis site is recorded on that date.”

**Gold standard:** clear on all four components. Expected answer type, proportion. Gold answer:

```
{"value": 0.275, "ci_low": 0.23837742433004616, "ci_high": 0.3149225368322568, "numerator": 143, "denominator": 520}
```

Gemini 4 Neon analyze answer:

```
{"ci_high": 0.314923, "ci_low": 0.238377, "denominator": 520, "numerator": 143, "value": 0.275}
```

**Methods (verbatim excerpt):** Used cancer_level_dataset_index.csv (joined with cancer_panel_test_level_dataset.csv to confirm all index cancers are sequenced; redcap_ca_index == 'Yes'). Selected each patient's key index cancer with stage_dx in {'Stage I', 'Stage II', 'Stage III', 'Stage I-III NOS'} and post-diagnosis distant metastasis (dmets_stage_i_iii == 1), yielding 523 unique patients (all with non-missing dx_to_dmets_days). For each patient, checked which of the 9 BPC site-specific distant metastasis timing variables (dx_to_dmets_{abdomen,bone,brain,breast,extremity,head_neck,liver,pelvis,thorax}_days) equaled dx_to_dmets_days. Excluded 3 patients with no recorded metastasis site matching dx_to_dmets_days (leaving denominator = 520). Counted patients with dx_to_dmets_liver_days == dx_to_dmets_days (numerator = 143) and computed the 95% Wilson score confidence interval using statsmodels.stats.proportion.proporti [truncated]

**Score:** accurate (|0.275 - 0.275| / |0.275| = 0.000%)

Gemma 4 26B A4B analyze answer:

{"value": 0.6226053639846744, "numerator": 325, "denominator": 522, "ci_low": 0.5802690503207173, "ci_high": 0.6631503260956382}


**Methods (verbatim excerpt):** Filtered for patients with Stage I, II, III, or Stage I-III NOS at diagnosis. Identified distant metastasis using `dmets_stage_i_iii == 1` for these stages. Excluded patients with no recorded metastasis site among `dmets_abdomen`, `dmets_bone`, `dmets_brain`, `dmets_breast`, `dmets_extremity`, `dmets_head_neck`, `dmets_liver`, `dmets_pelvis`, and `dmets_thorax`. Calculated the proportion of those with `dmets_liver == 1` using a Wilson score interval.

**Score:** major (|0.6226053639846744 - 0.275| / |0.275| = 126.402%)

**Comment:** Gemini 4 Neon identified the metastasis sites recorded on the date of the first distant metastasis by comparing each site-specific metastasis date with that date. Gemma 4 26B A4B used the site indicators dmets_<site>, which record whether a site was ever involved, so its numerator counted liver involvement at any time.

### Supplementary Methods: Technical details

This section gives the details behind the isolation, run-setting, and scoring summaries in the main Methods.

#### Isolation and integrity checks

Isolation is enforced technically rather than by instruction. The assess task is a single model API call with no tools. Each analyze agent runs in a mandatory, fail-closed Linux bubblewrap mount namespace that exposes only the current cohort’s data files and data dictionary (read-only), a writable scratch directory, an ephemeral home directory, and the software runtime; the repository, earlier runs, session histories, and the gold-standard directory are not mounted. Before each analyze run, a preflight check confirms from inside the sandbox that the gold-standard directory, earlier runs, and a planted canary file are unreachable; afterward, a postflight check scans every agent artifact, including outputs, scripts, and session transcripts, for gold-standard paths. A run with any finding is quarantined, and the scorer refuses to score it. Every run reported here passed both checks. These controls followed an August 2026 incident in which an earlier harness let agents read gold-standard files; no results from that harness, or from the benchmark’s earlier design, which asked agents to classify each question, select missing concepts from a fixed menu, and analyze it, are reported.

#### Run settings

**Recorded settings and tools.** Every run recorded the model and its reasoning effort, and every analyze run recorded the agent command-line interface (CLI) version, pinned for the whole run (Table 2). We used medium reasoning effort where a model offers it. Hosted web search was disabled in all Codex runs, Claude Code was limited to its Read, Glob, Grep, and Bash tools, and Antigravity’s web and Model Context Protocol tools were denied.

**Model routes.** Assess calls went through the Databricks AI Gateway (Anthropic Messages API) for Claude Opus 5.5 and Claude Haiku 5.5, the Vertex AI OpenAI-compatible endpoint for Gemini 4 Neon and Gemini 4 Hydrogen, the Vertex AI Responses endpoint for Muse Ember, Azure OpenAI v1 Chat Completions for GPT-6.1 Sol and GPT-6 Luna, and the OpenAI-compatible API of local vLLM servers for Qwen4-35B-A3B-FP8, Gemma 4 26B A4B, and MedGemma 2 26B A4B. For analyze, Claude Code reached the Claude models through the same Databricks gateway, and Codex reached the GPT models, Muse Ember, and the local models through Azure OpenAI, the Vertex AI Responses endpoint, and the local vLLM servers, respectively.

**Reasoning effort.** The Claude Opus 5.5 and Haiku 5.5 assess calls sent no effort parameter and therefore ran at Anthropic’s documented default, medium; their analyze runs set medium explicitly. Muse Ember ran at its model default on both tasks. Qwen4-35B-A3B-FP8 has no medium level, so high was used. Gemma 4 26B A4B and MedGemma 2 26B A4B run with thinking off by default on the vLLM server; thinking was switched on (effort value medium) for both tasks.

**Agent CLI versions.** The harness resolves the agent CLI once per analyze run and records its version on every attempt. The three earliest analyze runs (Claude Opus 5.5, Claude Haiku 5.5, and Muse Ember) predate per-attempt recording; their versions were verified from the runs’ session logs: Claude Code 2.1.337 on every answering attempt (one failed Claude Opus 5.5 attempt ran an older installation and was retried) and Codex 0.169.0.

**Time limits, retries, and repairs.** Each analyze question had a 60-minute limit and up to 3 attempts, followed by automatic repair passes for technical failures; only a complete final attempt was scored, and no reported run left a question unanswered. Analyze repairs were needed for 6 questions with GPT-6 Luna and 2 with GPT-6.1 Sol, because of Azure rate limits; each run needed one repair pass. Three GPT-6 Luna assess questions failed every attempt on Azure token-rate limits while the analyze run shared the same deployment; they were rerun alone and merged into the assess run, as recorded in its manifest, which changed its assess score from 62.0% to 62.6%. GPT-6.1 Sol ran its assess and analyze tasks one after the other and had no assess failures.

**Local-model bridge.** For local vLLM models, Codex connected to the server through a localhost bridge; all reported vLLM runs used a corrected bridge that passes the model’s reasoning back to Codex. An earlier version of the bridge dropped the reasoning from the model’s responses, so on later turns of an analyze session the model did not see its own earlier thinking, although the Gemma 4 and Qwen4 chat templates are designed to include it.

#### Scoring details

**Label and answer-type normalizations.** So that formatting slips with correct numbers were not scored as wrong analyses, one pair of surrounding double quotes on a category or term label was removed and labels were matched ignoring whitespace, and a one-term model answer was scored as the single ratio when the gold answer was one odds or hazard ratio.

**Ratios near 1 and zero scores.** When the gold hazard or odds ratio lies between (1/1.05) and 1.05, the relative difference on the log scale is unstable, so the absolute log difference is compared with log(1.05) and log(1.15) instead. A missing or unparseable point estimate, a non-positive hazard or odds ratio, and a nonzero estimate when the gold value is zero each score 0 points. A single categorical answer must match exactly after lowercasing and trimming.
